# Baseline Adjustment in Pharmacogenomic Change-from-Baseline Analyses: A Literature Review, Causal Framework, and Estimand-Based Perspective

**DOI:** 10.64898/2026.11.23.26368790

**Authors:** Yuhan Xie, Wujuan Zhong, Devan V. Mehrotra, Judong Shen

## Abstract

Baseline adjustment in pharmacogenomic genome-wide association studies (PGx GWAS) of change-from-baseline (CFB) outcomes remains controversial because baseline may play different causal roles depending on study design. In randomized clinical trials (RCTs), baseline may lie on the causal pathway from genotype to change-from-baseline, making adjustment useful for increasing the precision of genetic effect estimates and interpretation. In observational studies, however, baseline may instead function as a collider or treatment-selection variable, such that conditioning on baseline can induce bias or generate false-positive results. To reconcile the conflicting conclusions in the literature, we review prior work and synthesize the evidence into a causal framework that distinguishes three canonical roles of baseline in PGx CFB analyses: mediator, collider, and treatment-selection variable. We then focus on the mediator setting and show, through statistical derivation, simulations, and an application to IMPROVE-IT trial data, that baseline-adjusted and baseline-unadjusted models estimate different but interpretable estimands: the conditional and total genetic effects, respectively. Our findings suggest that the decision to adjust for baseline should be guided by study design, causal structure, and the target estimand rather than by a universal analytic convention. Furthermore, the framework presented in this paper helps explain apparently conflicting findings in the literature and provides practical guidance for baseline adjustment in PGx studies of CFB outcomes.

## 1. Introduction

Pharmacogenomics (PGx) seeks to explain interindividual variability in drug response, often by analyzing quantitative phenotypes such as low-density lipoprotein cholesterol (LDL-C) reduction after statin therapy or HbA1c lowering after metformin treatment ^1-3^. In many PGx studies, these phenotypes are defined as change-from-baseline (CFB), which naturally raises the question of whether baseline values should be included as covariates in statistical models for association analysis.

This baseline adjustment question is not unique to PGx; it parallels a longstanding debate in statistics and epidemiology on whether and when to adjust for baseline in outcome models, often discussed in the context of analysis of variance (ANOVA) versus analysis of covariance (ANCOVA). In randomized clinical trials (RCTs), baseline adjustment through ANCOVA is standard practice and is recommended by regulatory agencies ^4,5^, because randomization makes treatment assignment independent of baseline in expectation, and baseline adjustment can improve precision, reduce residual variance, and account for chance imbalance^6^. In observational studies, by contrast, the role of baseline adjustment depends on the causal structure, measurement quality, and estimand of interest rather than on routine adjustment rules alone^7^. Although adjusting for pre-exposure (e.g. baseline characteristics) can sometimes improve precision and power (like adjusting other covariates such as age and sex) ^8^, these benefits only occur if the baseline variables strongly predict the outcome and are independent of the exposure, such as genotype in PGx study. For instance, adjusting for patient age in a PGx study of statin response reduces the unexplained noise in LDL-C reduction, which tightens the confidence intervals and boosts statistical power. This works because age naturally influences cardiovascular and metabolic baseline health but is not causally affected by a patient’s inherited genotype. However, these statistical gains do not mean that baseline adjustment is always correct, or that it guarantees an unbiased estimate of the exposure’s true causal effect.

In observational studies, baseline adjustment can bias inference through multiple mechanisms, particularly when treatment timing, follow-up, or cohort selection depends on baseline variables. Here we summarize the evidence from the previous literature into the following categories:

1. Measurement error and regression to the mean (RTM): When a phenotype is measured with error or fluctuates within individuals, subjects with extreme baseline values tend to exhibit less extreme values upon repeated assessment. This artifactual drift toward the population mean can mimic true longitudinal change in the absence of an intervention, particularly when cohort entry or treatment selection is conditional on baseline values. ^9^ Adjusting baseline measured with errors can induce bias into the study. In genetic association studies of blood pressure response, McArdle and Whitcomb demonstrated via simulation that adjusting for an error-prone baseline biases estimated genetic effects on change from baseline (CFB), with the bias growing as measurement error and the genotype-baseline association increase. ^10^ Similarly, in latent change score models, Sorjonen et al. demonstrated in simulations and empirical re-analyses that regressing change on baseline status produced spurious predictor–change associations even when no true change occurred. ^11^ Gustavson and Borren further showed by Monte Carlo simulation that mis-modeled RTM biases the predictor–change association in opposite directions between baseline-adjusted regression and change-score models without baseline adjustment, and that selective attrition can either amplify or mitigate this bias, highlighting the need for explicit structural modeling of RTM alongside modern missing-data methods. ^12^
2. Horse-racing effect: When the exposure has already influenced the trajectory of the phenotype before baseline is assessed, the baseline value reflects both the exposure and the ongoing causes of change. For a germline genotype, which acts from conception, such effects are expected. Glymour et al. illustrated this mechanism using survey data. ^13^ Adjustment for baseline cognitive score substantially inflated the estimated effect of educational attainment on cognitive change compared with the models without baseline adjustment. Using causal diagrams for several plausible sets of assumptions, they showed that baseline adjustment often fails to remove confounding and can induce a spurious association between exposure and measured change. This bias arises when the exposure is associated with baseline status. In such cases, change-score analyses without baseline adjustment can yield unbiased causal estimates when the baseline-adjusted estimates are biased. ^13^
3. Collider bias from baseline adjustment: Collider bias arises when analyses condition on a common effect of two variables (a collider), which opens a non-causal path between them that would otherwise be blocked. Using theory, simulation and examples from published GWAS, Aschard et al. showed that adjusting for a heritable covariate achieves its intended purpose only when the genetic variant has no effect on the covariate or when the covariate-outcome correlation is fully explained by a direct effect of the covariate on the outcome. ^14^ Day et al. provided an empirical example in the UK Biobank: adjustment for height, a collider between autosomal genotypes and sex, induced over 200 spurious genome-wide significant genotype–sex associations. ^15^
4. Baseline’s causal role and the estimand: Even in the absence of measurement error and selection, whether an adjusted or unadjusted analysis is meaningful depends on the causal role of baseline. Tennant et al. used directed acyclic graphs (DAGs) and simulations of three scenarios in which the baseline outcome was a competing exposure (a cause of the follow-up outcome that neither causes nor is caused by the exposure), a confounder, or a mediator of the effect of the exposure on the follow-up outcome ^16^. They compared change-score analyses with the appropriate estimators of the total and direct causal effects. Change-score analyses gave meaningful causal estimates only when baseline was a competing exposure. When baseline was a confounder or mediator, change scores estimated obscure quantities that could differ substantially in magnitude, and even in sign, from the total and direct effects. When baseline is a mediator, the appropriate estimators are regressions of the follow-up outcome: adjusted for baseline to estimate the direct effect, and unadjusted to estimate the total effect. Accordingly, the authors recommended that all causal effects of interest be formally identified using DAGs and estimated accordingly, and that previous observational analyses of change scores be viewed with caution.

In summary, in the broader context of literature, studies often reach different conclusions, regardless of RCTs or observational studies, because they have different underlying causal structures and, in some cases, different targeted estimands.

Recent PGx studies illustrate this context dependence by examining whether baseline should be included as a covariate in drug-response CFB analyses, but their conclusions depend on the study context (Table 1). Our literature review results show that the four studies differ in study design and causal assumptions about baseline. Oni-Orisan et al. (2020) ^17^ showed in observational statin-response GWAS that adjusting for baseline can generate false-positive associations when genetic variants are strongly related to the pre-treatment biomarker. In contrast, Zhang et al. ^18^ considered a mediation framework in which baseline lies on the causal pathway from genotype to CFB and demonstrated through simulations and analysis of the IMPROVE-IT trial that baseline adjustment can improve calibration and preserve nominal type I error for the PGx effect on CFB. Sadler et al. ^19^, using observational EHR-based biobank data, found that conditioning on baseline can reintroduce genetic effects associated with the baseline phenotype into the estimated drug-response phenotype, thereby creating spurious association signals and supporting the use of baseline-unadjusted analyses. Most recently, Atapattu Mudiyanselage simulated an LDL-C statin GWAS and showed that adding baseline as a covariate induced severe collider bias when treatment is selected based on baseline values. ^20^ The author also evaluated two existing corrections for related selection mechanisms, Dudbridge’s index-event bias adjustment ^21^ and Slope-Hunter ^22^. The Dudbridge adjustment achieved only partial improvement and Slope-Hunter worsened calibration, indicating that these corrections need adaptation before they can be applied to CFB outcomes. ^20^

**Table 1.** Overview of four representative pharmacogenomic studies illustrating context-dependent interpretation of baseline adjustment in CFB analyses.

| **Study** | **Data source** | **Study design** | **Conclusion on baseline adjustment** | **Implications for estimand** |
|---|---|---|---|---|
| Oni-Orisan et al. (2020)<sup>17</sup> | Kaiser Permanente GERA cohort (N = 34,874 statin users) | Observational EHR cohort (statin-response GWAS) | Baseline adjustment introduces false-positive associations; recommends baseline-unadjusted analyses | Baseline-adjusted model may not be valid |
| Zhang et al. <sup>18</sup> | IMPROVE-IT PGx GWAS (N = 5,661 European subjects) | RCT (Simulation study plus randomized-trial application) | Baseline adjustment preserves type I error when baseline lies on the causal pathway; recommends baseline-adjusted analyses | Baseline-adjusted model estimates a conditional effect |
| Sadler et al. <sup>19</sup> | UK Biobank (N = 41,732) and All of Us (N = 14,277) | Observational EHR cohorts (PGx GWAS across two national biobanks) | Baseline adjustment may induce spurious associations; recommends baseline-unadjusted model | Baseline-adjusted model may target a biased quantity |
| Atapattu Mudiyanselage<sup>20</sup> | Simulated data (1,000 replicates, N = 20,000) | Observational study (Simulation of threshold-based statin initiation in observational data) | Baseline adjustment induces collider bias under the treatment-assignment scenarios examined; recommends baseline-unadjusted model | Baseline-adjusted model may be biased under treatment selection |
| Overall | Observational EHR, RCT, simulated data | Observational EHR, RCT, simulation evidence | No universal rule; based on baseline role in the causal structure | Estimand depends on baseline role |

These apparently conflicting conclusions are best understood as context dependent rather than contradictory, because baseline can play different causal roles across study designs. DAGs are now widely used in epidemiology and clinical studies to represent assumed causal relationships and to determine when adjustment for a covariate opens or blocks a biasing path ^23,24^. In PGx studies, baseline can play different causal roles depending on the study design: it may lie on the causal pathway between genotype and CFB, it may act as a collider in observational settings, making conditioning on baseline a source of bias, or it may be part of the treatment-assignment mechanism. In other words, the baseline adjustment question is not merely statistical; it is causal. Baseline may represent a mediator of genotype effects, a collider influenced by genotype and unmeasured factors, or a selection variable related to treatment initiation. As a result, conditioning on baseline can either improve inference or induce bias, depending on the underlying study design and phenotype construction. Although general comparisons between analysis of covariance (ANCOVA) and change-score analysis exist for observational data, no framework has yet unified randomized clinical trial (RCT) and observational settings for PGx CFB outcomes or provided design-specific guidance on baseline adjustment across both settings. In this study, we show that the disagreement in the PGx literature reflects not a contradiction in statistical methods, but differences in the causal role of baseline and in the estimand targeted by each analysis. We then synthesize the evidence from PGx literature using a causal framework for PGx analyses of CFB outcomes. Section 2 introduces DAGs representing the three typical example causal structures for baseline: mediator, collider, and treatment-selection variable. Section 3 examines the estimand difference under the mediation structure using statistical derivation, simulation studies, and application to clinical trial data. Section 4 provides practical guidance on baseline adjustment across study designs in PGx studies. Finally, concluding remarks are offered in Section 5.

## 2. Causal Framework: Three Canonical Structures for Baseline in PGx Studies

Whether baseline adjustment is appropriate, and which estimand is targeted, depend on the causal structure underlying the data-generating process. In PGx studies with CFB outcomes, baseline may function as a mediator, a collider, or a selection variable, and these roles determine both whether baseline should be included as a covariate and how the resulting coefficient should be interpreted. To make this distinction explicit, we consider three typical example DAGs that capture the structures most relevant to PGx analyses of quantitative drug-response phenotypes.

### 2.1 Notation

Let *G* denote a single nucleotide polymorphism (SNP) of interest and *X* a vector of observed covariates such as age, sex, and ancestry principal components. Let *Y*_0_ denote the baseline phenotype, *Y*_1_ the follow-up phenotype, both analyzed on the natural-log scale (*ln*) where appropriate. Let CFB= Δ*Y* = ln *Y*_1_ - ln *Y*_0_ denote change from baseline. Let T denote treatment, and let *U* denote an unmeasured factor such as lifestyle, comorbidity burden, or subclinical disease severity that may influence both baseline and follow-up phenotypes. For brevity, we use CFB or Δ*Y* interchangeably to denote ln *Y*_1_ - ln *Y*_0_ throughout. Here, we define a genetic (or PGx) effect on CFB as the association of genotype with CFB within a treatment/control arm.

The role of baseline depends on the causal data-generating mechanism. In some study designs, treatment is assigned independently of baseline phenotype values, as in most randomized clinical trials. In others, treatment is initiated based on baseline, and then treatment itself becomes part of the pathway from baseline to follow-up. These distinctions determine whether baseline adjustment identifies a meaningful causal estimand or instead introduces bias by conditioning on a mediator, collider, or selection variable.

### 2.2 Three canonical DAGs

#### 2.2.1 Mediator structure

In the mediator structure (Figure 1A), genotype influences the baseline *Y*_0_, baseline influences follow-up *Y*_1_, and genotype may also have a direct effect on *Y*_1_ . Baseline *Y*_0_ therefore mediates part of the effect of genotype on the follow-up phenotype *Y*_1_ and, consequently, on the derived CFB outcome. Under this structure, adjusting for baseline blocks the mediated path and yields the conditional genetic effect on CFB, whereas not adjusting for baseline yields the total genetic effect, which combines both the direct and mediated components.

**Figure 1.**
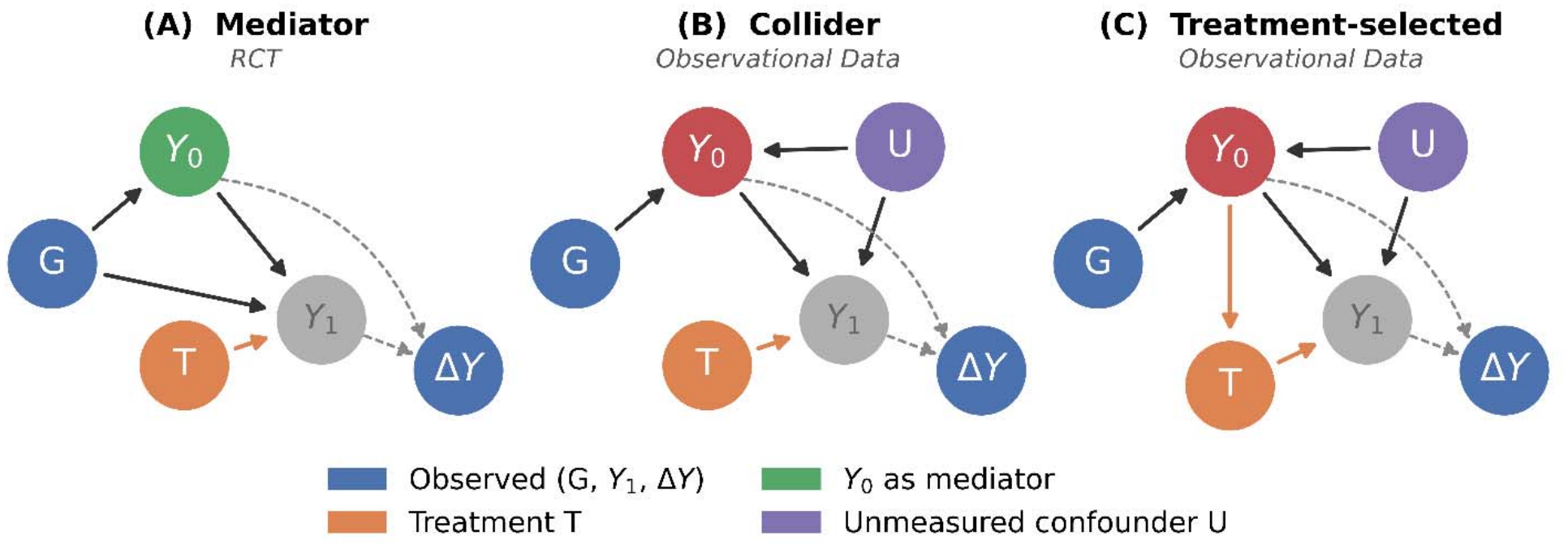
Three canonical causal structures for the distinct roles of baseline in PGx studies of change-from-baseline phenotypes. Solid directed edges denote causal effects; dashed grey edges from *Y*_1_ and *Y*_0_ to *ΔY* denote the arithmetic definition *ΔY* = ln *Y*_1_ - ln *Y*_0_, not causal relationships. (A) Mediator structure. The causal edges are *G* → *Y*_0_, *Y*_0_ → *Y*_1_, *T* → *Y*_1_, and *G* → *Y*_1_. Baseline lies on the causal pathway from *G* to *Y*_1_, and no unmeasured factor connects *Y*_0_ and *Y*_1_. (B) Collider structure. The causal edges are *G* → *Y*_0_, *Y*_0_ → *Y*_1_, *T* → *Y*_1_, *U* → *Y*_0_, and *U* → *Y*_1_. *Y*_0_ is a collider on the non-causal path *G* → *Y*_0_ ← *U* → *Y*_1_ → Δ*Y*. Conditioning on *Y*_0_ opens the non-causal path and induces a spurious association between *G* and *Y*_1_ that reflects *U*, not any causal effect of *G*. (C) Treatment selected by baseline structure. The causal edges are *G* → *Y*_0_, *Y*_0_ → *Y*_1_, *U* → *Y*_0_, *Y*_0_ → *T, T* → *Y*_1_, and *U* → *Y*_1_. Treatment is initiated based on whether the baseline phenotype *Y*_0_ meets a clinical threshold. Analyzing treated and untreated individuals separately conditions on treatment status *T*, a descendant of the collider *Y*_0_. This can open the non-causal path *G* → *Y*_0_ ← *U* → *Y*_1_ → Δ*Y*, creating an association between *G* and *U* within either treatment stratum.

Two estimands follow from the notation of the mediator structure and are used throughout. The total genetic effect 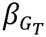, is the population-average effect on CFB of a one-copy increase in genotype, marginalizing over baseline; it is the target of the regression of CFB on genotype alone. The conditional genetic effect, 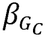, is the average effect on CFB of a one-copy increase in genotype holding baseline fixed; it is the target of the regression of CFB on genotype and baseline. We denote 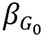 for the effect of genotype on baseline and 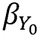 for the regression coefficient of CFB on baseline. A detailed explanation of the two estimands 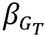 and 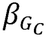, under the mediator structure, is provided in Section 3. The next two structures illustrate observational study scenarios in which baseline adjustment induces spurious associations between genotype and CFB.

#### 2.2.2 Collider structure

In the collider structure (Figure 1B), genotype and an unmeasured factor both influence baseline, and the unmeasured factor also influences follow-up. Baseline is therefore a collider on the non-causal path linking genotype and follow-up through the unmeasured factor. Conditioning on baseline opens this non-causal path *G* → *Y*_0_ ← *U* → *Y*_1_ → Δ*Y* and induces an association between genotype and CFB that reflects the unmeasured factor, rather than a true causal effect of genotype on CFB.

In this setting, the baseline-adjusted regression coefficient does not generally identify a meaningful causal effect. Instead, it represents a mixture of any true causal effect and a bias term arising from the opened collider path. This structure is especially relevant in observational EHR studies, where unmeasured determinants of disease severity, health behaviors, or care-seeking may affect both baseline and follow-up measurements.

#### 2.2.3 Treatment-selection structure

In the treatment-selection structure (Figure 1C), treatment is initiated when the baseline phenotype meets a clinical threshold (e.g. *Y*_0_ > *y*_0_ ). Genetic associations with CFB in PGx studies may be conducted separately in treated (*T*= 1) and untreated individuals (T= 0). Conditioning on treatment status, a descendant of the collider *Y*_0_, potentially opens the non-causal path *G* → *Y*_0_ ← *U* → *Y*_1_ → Δ*Y* and induces an association between *G* and *U* within each stratum even without explicitly adjusting for baseline *Y*_0_. Because *U* also affects *Y*_1_, the induced association between *G* and *U* can distort the estimated genetic association with CFB, even when baseline is not included as a covariate. This is selection-induced collider bias; when treatment initiation is considered the index event, it may also be described as index-event bias.

This structure is relevant to observational EHR studies in which treatment initiation depends on clinical thresholds such as LDL-C values exceeding guideline-based cut points. Analyzing untreated individuals along with treated individuals may help identify potential bias, but does not automatically eliminate it, because both strata are selected according to baseline (the analysis conditions on T). Genetic associations with CFB should therefore be interpreted cautiously, particularly when no bias-correction method has been shown to be appropriate for the treatment-selection mechanism. ^20^

It is worth noting that these three baseline causal structures are canonical rather than exhaustive. Real PGx studies may be more complex and combine features from more than one causal structure.

### 2.3 Trial versus EHR: mapping study design to causal structure

The three causal structures are naturally shaped by the distinction between randomized trials and observational EHR studies (Table 2). In RCTs, treatment is typically assigned independent of baseline phenotype by design, measurement timing is standardized and follow-up measurement is protocolized, and there are fewer confounding factors. This makes the mediator structure (Figure 1A) a reasonable working approximation in RCT settings and under this structure both the total and conditional genetic effects on CFB are identifiable and interpretable.

**Table 2.**
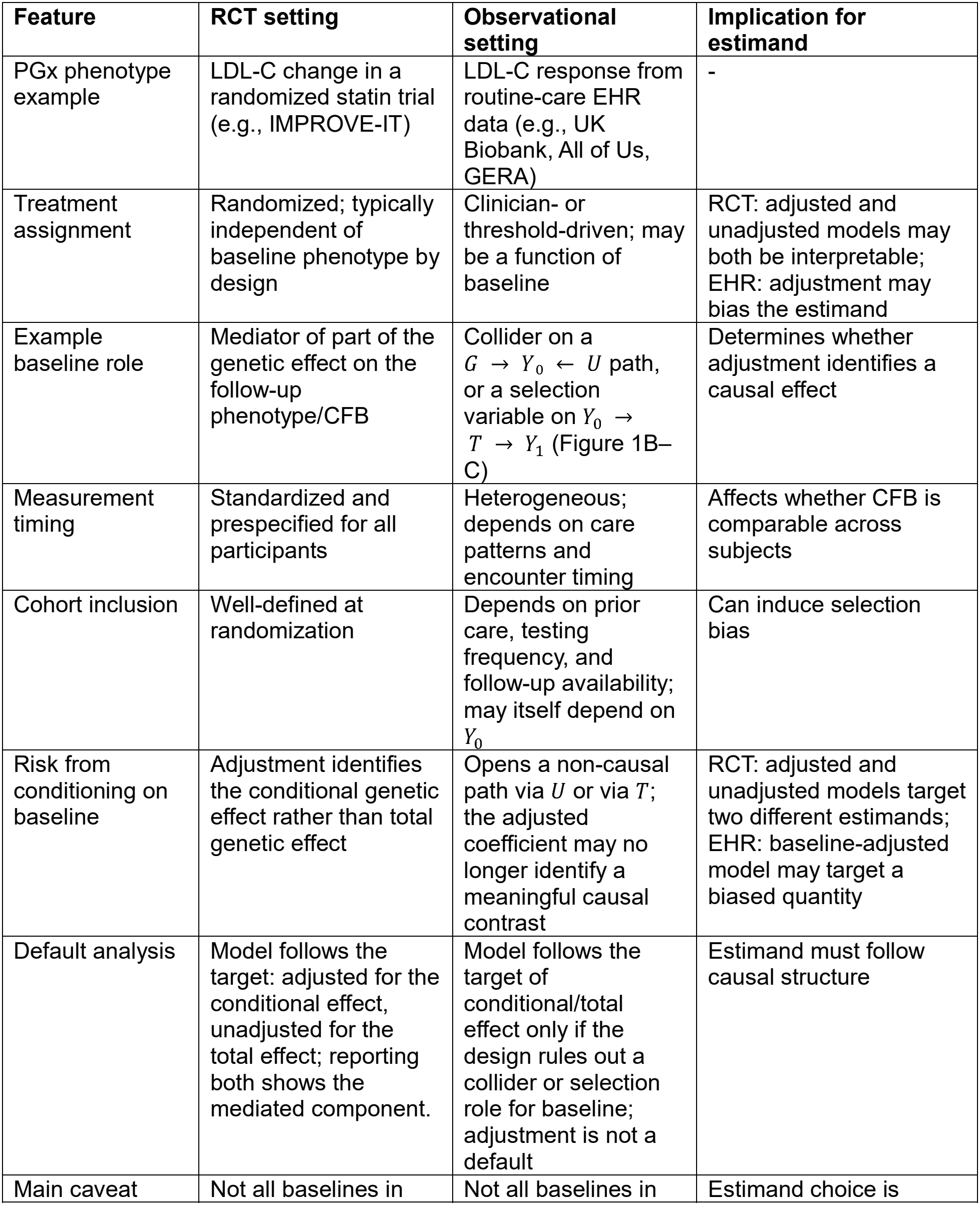
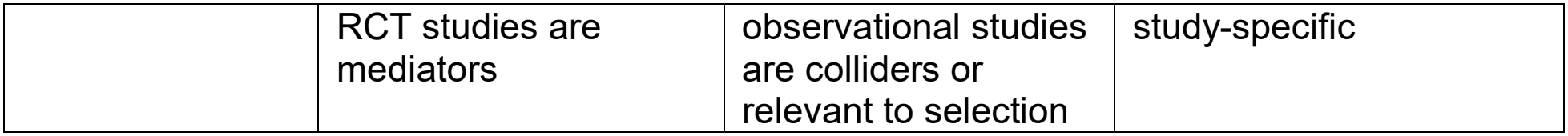
Differences between RCT and observational studies typically shaping the causal roles of baseline.

| **Feature** | **RCT setting** | **Observational setting** | **Implication for estimand** |
|---|---|---|---|
| PGx phenotype example | LDL-C change in a randomized statin trial (e.g., IMPROVE-IT) | LDL-C response from routine-care EHR data (e.g., UK Biobank, All of Us, GERA) | - |
| Treatment assignment | Randomized; typically independent of baseline phenotype by design | Clinician- or threshold-driven; may be a function of baseline | RCT: adjusted and unadjusted models may both be interpretable; EHR: adjustment may bias the estimand |
| Example baseline role | Mediator of part of the genetic effect on the follow-up phenotype/CFB | Collider on a *G* → *Y*<sub>0</sub> ← *U* path, or a selection variable on *Y*<sub>0</sub> → *T* → *Y*<sub>1</sub> (Figure 1B–C) | Determines whether adjustment identifies a causal effect |
| Measurement timing | Standardized and prespecified for all participants | Heterogeneous; depends on care patterns and encounter timing | Affects whether CFB is comparable across subjects |
| Cohort inclusion | Well-defined at randomization | Depends on prior care, testing frequency, and follow-up availability; may itself depend on *Y*<sub>0</sub> | Can induce selection bias |
| Risk from conditioning on baseline | Adjustment identifies the conditional genetic effect rather than total genetic effect | Opens a non-causal path via *U* or via *T*; the adjusted coefficient may no longer identify a meaningful causal contrast | RCT: adjusted and unadjusted models target two different estimands; EHR: baseline-adjusted model may target a biased quantity |
| Default analysis | Model follows the target: adjusted for the conditional effect, unadjusted for the total effect; reporting both shows the mediated component. | Model follows the target of conditional/total effect only if the design rules out a collider or selection role for baseline; adjustment is not a default | Estimand must follow causal structure |
| Main caveat | Not all baselines in RCT studies are mediators | Not all baselines in observational studies are colliders or relevant to selection | Estimand choice is study-specific |

In observational studies, by contrast, treatment is often clinician- or threshold-driven, so baseline often lies on the selection path into treatment (Figure 1C). Measurement timing and cohort inclusion are heterogeneous, and unmeasured determinants of disease severity are rarely captured in the record. In addition, baseline measurements in EHR data are often affected by measurement errors and biological variability. Therefore, adjusting for baseline under these scenarios may not only attenuate effect estimates toward the null, but also distort associations and exacerbate residual bias^7^. Accordingly, an unmeasured factor linking baseline and follow-up phenotype is plausible (Figure 1B), suggesting potential collider and treatment-selection structures. Under either structure, conditioning on baseline opens a non-causal path.

The mapping is a heuristic, rather than a rule. Some pragmatic trials embed threshold-based enrichment and inherit Figure 1C; some carefully designed EHR cohorts with negligible unmeasured confounding approximate Figure 1A. The DAG for a given study must be examined considering its phenotype definition, treatment-selection mechanism and follow-up structure.

Among these three structures, the mediator setting is the only one in which both adjusted and unadjusted analyses can be given a causal interpretation, although they target different estimands. For that reason, we focus on this structure in Section 3. Zhang et al. studied an RCT setting using both simulation and real data, treating baseline as a mediator and showed that baseline adjustment preserved type I error ^18^. We broadened their conceptual framework to target different estimands, while focusing the theoretical derivation and empirical work in Section 3 on the mediator structure.

## 3. Total and Conditional Genetic Effects Under the Mediator Structure

### 3.1 Theoretical relationship

Section 2.2.1 defines the total and conditional genetic effects and establishes under the mediator structure in Figure 1A. This section parameterizes the mediation structure and derives the algebraic relationship between the two estimands. More specifically, under the mediator structure, we further parameterize the relationships among genotype, baseline, and CFB to show that the coefficient from the baseline-unadjusted model equals the coefficient from the baseline-adjusted model plus the component mediated through baseline.

The distinction between total and conditional estimates is illustrated in Figure 2, which parameterizes the mediator structure of Figure 1A. In a baseline-adjusted model (Figure 2A), the relationship between genotype (*G*), baseline (ln *Y*_0_ ) and CFB (ln *Y*_1_ - ln *Y*_0_) forms a DAG, with the edges labeled by the regression coefficients used in the derivation of the total and conditional effects on CFB. A baseline-adjusted model closes the mediated path through baseline and yields the conditional effect given baseline. In contrast, a baseline-unadjusted model (Figure 2B) captures the total effect, combining the conditional effect with any component mediated through baseline.

**Figure 2.**
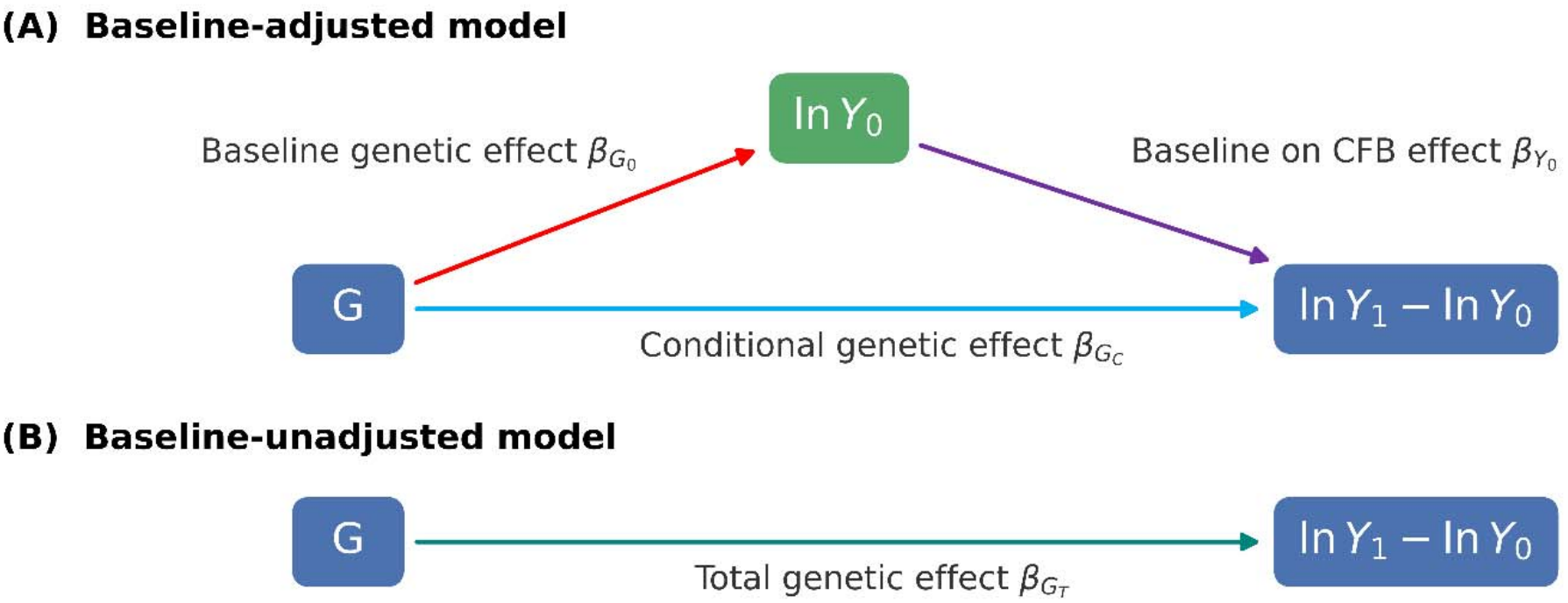
Total versus conditional genetic effects under the mediator structure. (A) Baseline-adjusted model; (B) Baseline-unadjusted model. A baseline-unadjusted model estimates total effects (conditional effect + mediated effect via baseline), while a baseline-adjusted model estimates the conditional effect only.

Recall from Section 2.1 that *G* is the SNP of interest, *X* is a vector of observed covariates such as age, sex, and genetic principal components, etc. ln *Y*_0_ is the natural logarithm of baseline, and ln *Y*_1_ - ln *Y*_0_ is CFB, the log ratio 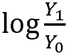. We consider a simple linear mediation model linking genotype, baseline, and CFB. We assume the model follows standard assumptions of linearity, no unmeasured confounding of the relationships among genotype, baseline, and CFB conditional on *X*, and no interaction between *G* and baseline in the CFB model.

#### Baseline model

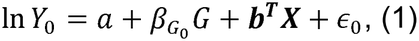

where *a* is the intercept, 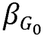 is the effect of genotype on baseline, b is the vector of covariate effects on baseline.

#### Baseline-adjusted model

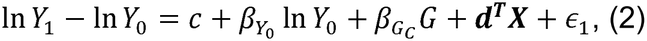

where *c* is the intercept, 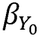 is the effect of baseline on *CFB*, and 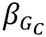 is the conditional genetic effect on CFB, *d* is the vector of covariate effects on CFB.

For comparison, the baseline-unadjusted model for CFB is as follows.

#### Baseline-unadjusted model

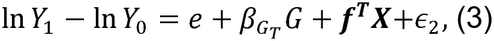

where *e* is the intercept, 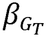 is the total genetic effect on *CFB, f* is the vector of covariate effects on CFB.

After substituting equation (1) into equation (2), the baseline-adjusted model becomes:

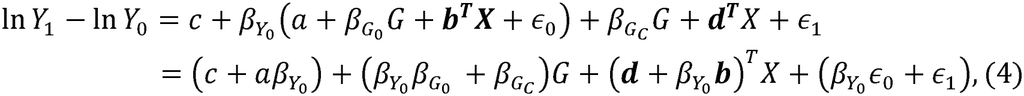

This expression corresponds to the baseline-unadjusted model (or total effect model) (Equation 3), with the following parameter relationships:

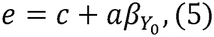

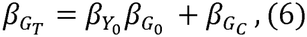

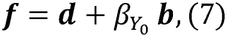

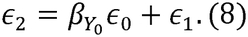

Equation (6) establishes the key relationship between the total and conditional genetic effects: the total effect 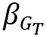 equals the conditional effect 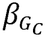 plus the mediated effect 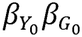. Thus, the total estimate combines both the estimates from conditional and baseline-mediated pathways, whereas the baseline-adjusted model estimates only the conditional effect. If either 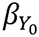 or 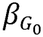 is zero, the total genetic effect 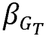 is the same as the conditional effect 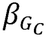; otherwise, if both are non-zero, they are different. This theoretical result aligns with the conclusions of Zhang et al. ^18^.

### 3.2 Simulation studies

The following simulations use the mediator structure in Figure 1A as the data-generating mechanism and therefore evaluate the adjusted and unadjusted models only under that causal setting. Because this ground truth model contains no unmeasured confounders or selection pathways, the results apply specifically to Figure 1A and do not generalize to the collider structure (Figure 1B) or treatment-selection structure (Figure 1C).

Using settings similar to those used by Zhang et al. ^18^ under the mediation framework ^25-27^, baseline and outcome were generated under linear models. The baseline *Y*_0_ and the outcome *Y*_1_ were generated as:

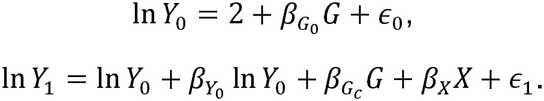

And the change-from-baseline (CFB) was defined as:

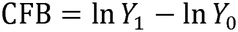

Here, the covariate *X* was simulated as *X*∼Uniform (30, 100), with fixed effect β_*X*_= −0.002 on CFB in all settings. Genotype *G* was simulated as *G*_*i*_ ∼Binomial (2, *MAF*), *i* = 1,..,*n* and sample size was varied from 2000, 5000, 7500, and 10,000 and minor allele frequency (MAF) as 0.1. The regression errors ϵ_0_ and ϵ_1_ were assumed to be independent and follow a standard normal distribution. We varied the genetic effect on baseline 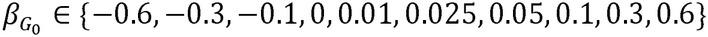, the effect of baseline on CFB 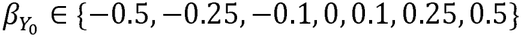, and the conditional genetic effect on CFB 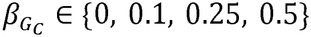.

Each simulation setting was replicated 10^6^ times. The baseline-adjusted and unadjusted models were then fitted in parallel. Specifically, the baseline-adjusted and unadjusted models (M_adj_, M_unadj_) were defined as:

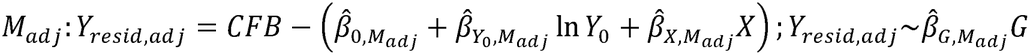

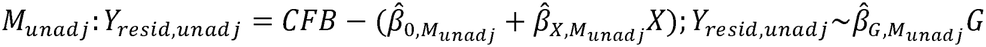

where *Y*_*resid,adj*_ and *Y*_*resid,unadj*_ denote the residuals obtained after regressing CFB on the predictors specified in *M*_*adj*_ and *M*_*unadj*_ models, respectively. In the *M*_*adj*_ model, 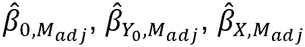, and 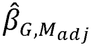 are the effect size estimates of intercept, baseline ln *Y*_0_, covariate *X*, and genotype *G*, respectively. In the *M*_*unadj*_ model, 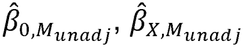, and 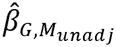 are the corresponding effect size estimates without baseline adjustment.

We evaluated the type I error under the null hypothesis 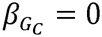, and statistical power under the alternative hypothesis 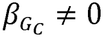. The empirical type I error and power are defined as the proportion of *p*-values less than the alpha level (α) 10^−4^. We also compared the true value of β_*G*_ with its values estimated by both baseline-adjusted model 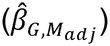 and unadjusted model 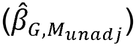. As derived previously (Equation 6), the baseline-unadjusted estimator satisfies the following relationship theoretically with the baseline-adjusted estimator:

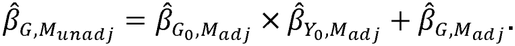

The type I error heatmap (Figure 3) reveals a clear distinction between the performance of these two models. The baseline-adjusted model (*M*_*adj*_ ) maintained type I error at or below the significance level across all combinations of 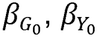 and sample size, with slight deflation (blue shading) in some settings. In contrast, the unadjusted model (*M*_*unadj*_) exhibited substantial type I error inflation (red shading) when the mediation component was non-zero 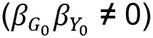, with the degree of inflation increasing with the magnitude of 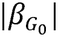 and 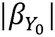. Notably, the unadjusted model’s type I error was well-controlled only when 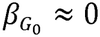 or 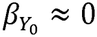 (the white horizontal/vertical band), confirming that inflation arises specifically from conflation of the total and conditional estimands through the baseline-mediated pathway.

**Figure 3.**
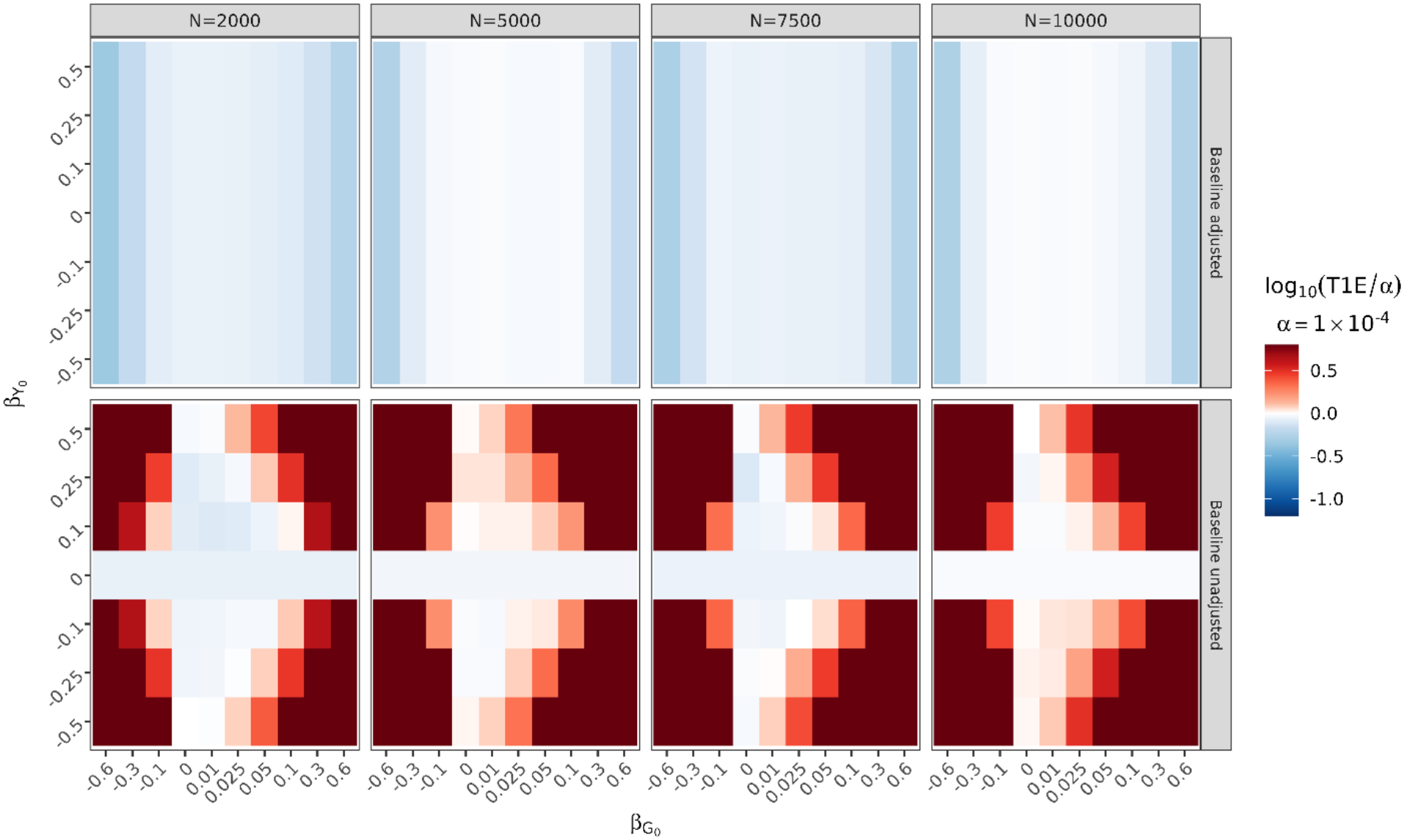
Type I error heatmap for the baseline-adjusted model (top row) and baseline-unadjusted model (bottom row). The panels from left to right show the type I error under different sample sizes. The x-axis is the value of 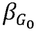, y-axis is the value of 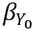. Color encodes the values of log(Type I error / α), where blue indicates deflation and red indicates inflation relative to the nominal significance level (α = 10^−4^). The baseline-adjusted model maintains type I error near or below the nominal level across all parameter settings, while the baseline-unadjusted model exhibits substantial inflation when 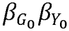 is larger than 0.

In the power analysis, when 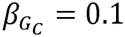, the baseline-adjusted model displayed approximately constant power across the parameter grid that scaled predictably with sample size, whereas the baseline-unadjusted model showed irregular power patterns strongly dependent on the direction and magnitude of 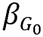 and 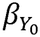 (Figure 4). While some parameter combinations yielded higher power for the baseline-unadjusted model, this apparent advantage was confounded by type I error inflation as the bottom row of Figure 4 shows, where settings with the baseline-unadjusted model exhibited type I error inflation exceeding 10% are greyed out. After this correction, the power performance of the two models is comparable across most valid settings, consistent with the findings of Zhang et al. ^18^. This demonstrates that the unadjusted model’s apparent power advantages in certain configurations reflect the baseline-mediated component of β_GT_ rather than greater power to detect the conditional effect.

**Figure 4.**
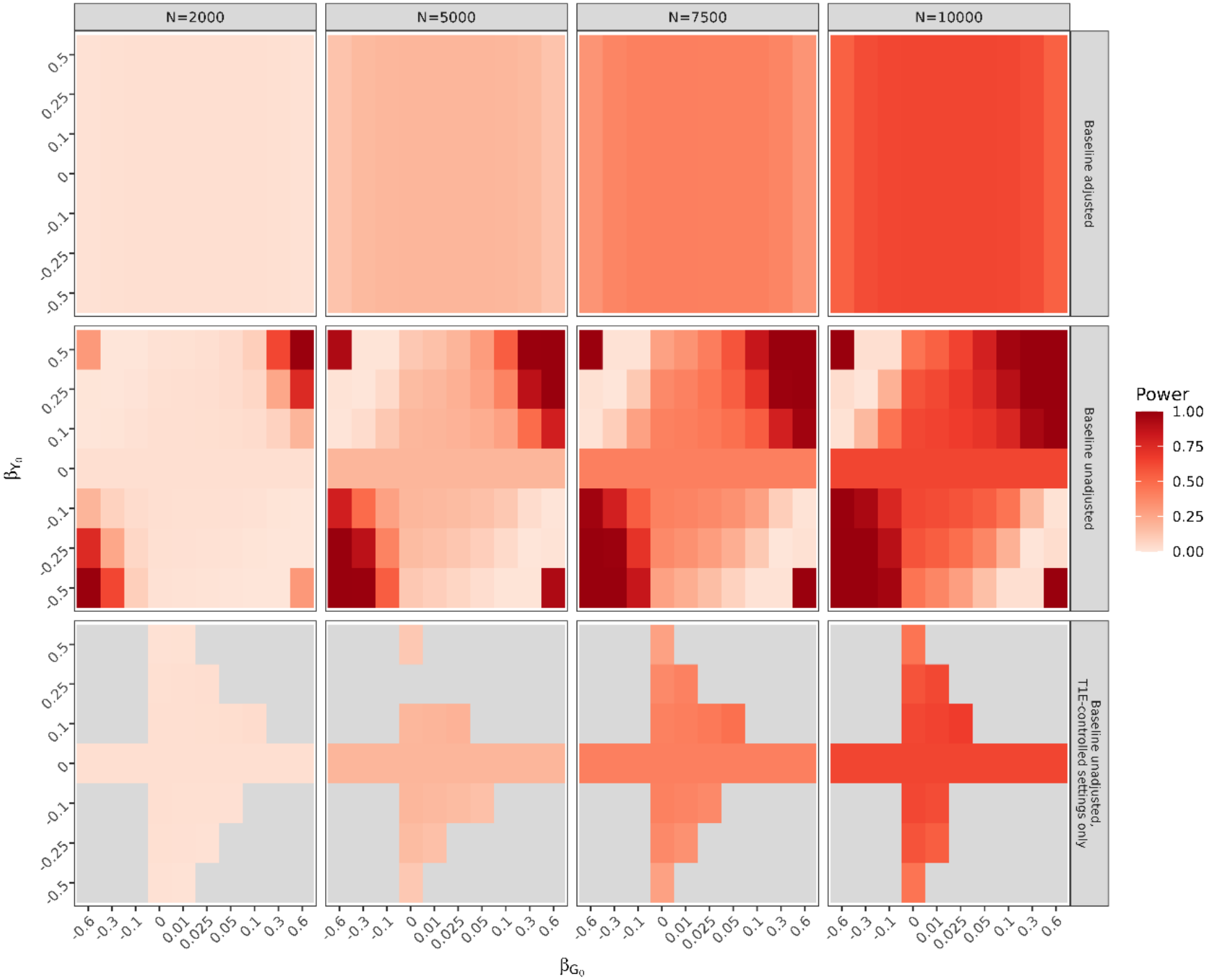
Power heatmap for the baseline-adjusted model (top row), baseline-unadjusted model (middle row), and baseline-unadjusted model restricted to settings with controlled type I error (bottom row) under a conditional genetic effect of 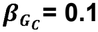. The panels from left to right show the power under different sample sizes. Color intensity represents statistical power (0 to 1). The baseline-adjusted model shows uniformly distributed power across all settings with varied 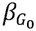 and 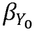, whereas the baseline-unadjusted model exhibits irregular power patterns that depend strongly on the direction and magnitude of 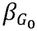 and 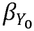. After excluding settings with type I error > 10% (shown in gray), the power pattern of the baseline-adjusted model remains unchanged (the same as top row), whereas the baseline-unadjusted model contains a large gray region, indicating that its apparent power advantage in some settings is driven by type I error inflation.

This pattern was not specific to 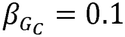. At 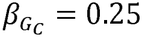 and 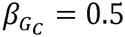 (Supplementary Figs. 1 and 2), the baseline-adjusted model showed uniformly high power across all combinations of 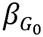 and 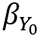, reaching near 100% at N = 5000 and larger sample sizes. By contrast, the baseline-unadjusted model showed a power pattern driven by 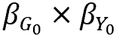, with the lowest power in the upper-left and lower-right corners, where 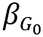 and 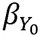 had opposite signs. In these settings, the mediated component partially offset the conditional effect, attenuating the quantity tested by the baseline-unadjusted model, 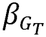 toward zero. For example, when 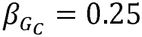 (Supplementary Fig. 1), 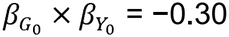 in both corners, giving 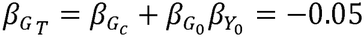. In addition, larger conditional effects increased power for both models but did not expand the region in which the baseline-unadjusted model controlled type I error.

We further compare each model’s estimate with the conditional genetic effect under the mediator structure. This comparison shows that the baseline-adjusted model provides more accurate estimates of the conditional genetic effect 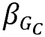 (Figure 5). Under the null hypothesis 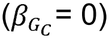, the baseline-adjusted model showed negligible bias across all parameter settings and sample sizes (i.e., uniformly light shading in the top row) The baseline-unadjusted estimate, however, deviated from 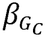 by an amount that varied with both the magnitude and sign of 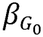 and 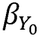 (blue and red gradient patterns in the bottom row). This discrepancy relative to the conditional effect is consistent with the theoretical relationship established in Equation 6: the unadjusted estimator conflates the conditional effect with the baseline-mediated pathway, producing estimates whose direction and magnitude depend on the product of 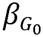 and 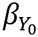 and 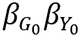 measures the error incurred when an unadjusted estimate is interpreted as a conditional effect.

**Figure 5.**
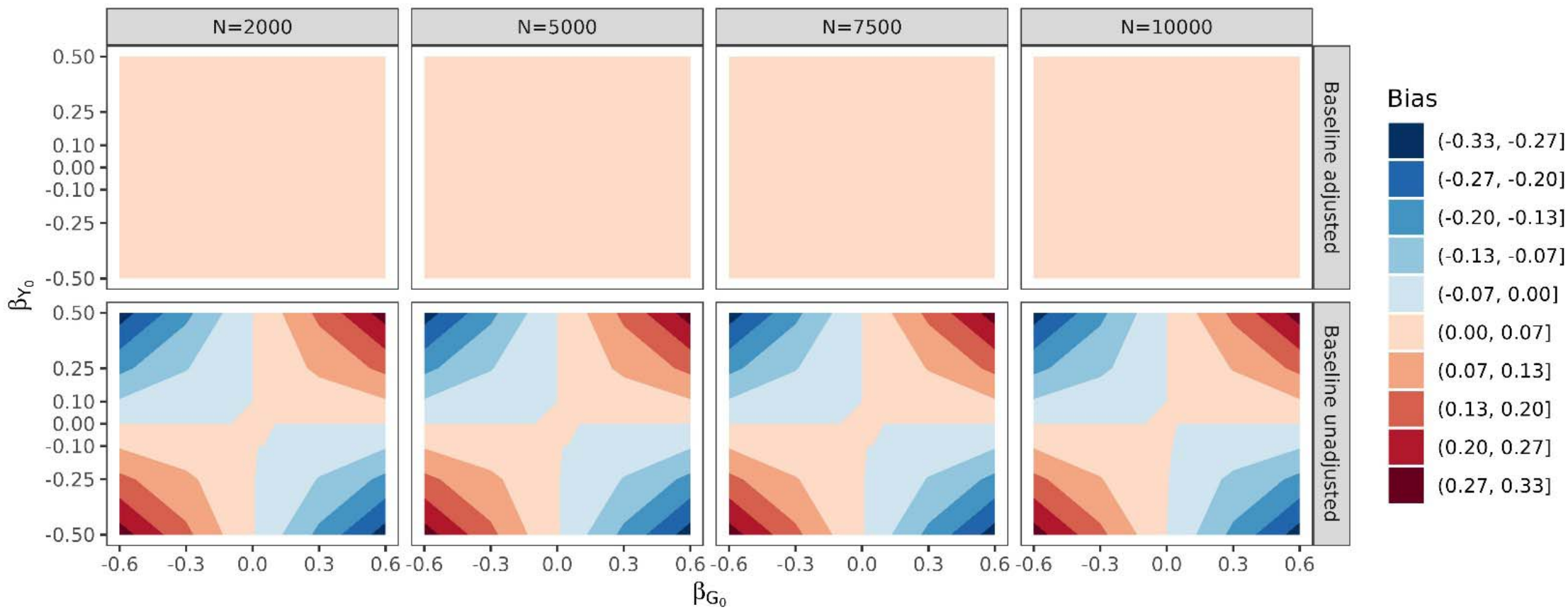
Heatmap of the deviation from the conditional effect 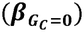 for the baseline-adjusted model (top row) and baseline-unadjusted model (bottom row) across sample sizes *N* = 2000, 5000, 7500, 10000. Color encodes the magnitude and direction of bias, with blue indicating negative bias and red indicating positive bias. The baseline-adjusted model shows negligible bias across all parameter settings, while the baseline-unadjusted model exhibits bias that depends on 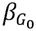 and 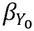, consistent with the theoretical relationship in Equation 6.

We observed similar patterns when 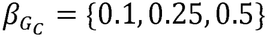 (Supplementary Figs. 3–5): the baseline-unadjusted panels had larger deviation from the conditional effect around corners that depends on 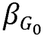 and 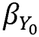, whereas the baseline-adjusted panels remained close to zero across all parameter settings and sample sizes. In summary, baseline-adjusted models consistently controlled type I error. After excluding the scenarios with type I error inflation (red area in Figure 3), the power performance of the two models is comparable. Although relative performance varied with the direction of effects, baseline-unadjusted models produced biased effect size estimates.

Taken together, these simulation results demonstrate that under the mediator structure (Figure 1A), baseline adjustment yields valid tests and estimates of the conditional genetic effect, whereas the unadjusted model, which targets the total effect, should not be used to infer a conditional effect. The simulations do not address settings where baseline is a collider (Figure 1B) or where treatment selection depends on baseline (Figure 1C); those structures require different analytic strategies as discussed in Section 2.

### 3.3 Application to PGx IMPROVE-IT GWAS data

IMPROVE-IT is a phase 3b, multicenter, double-blind, randomized study to establish the clinical benefit and safety of Vytorin (Ezetimibe/Simvastatin combined therapy: 10mg + 40mg [Simva+Ez]) versus Simvastatin monotherapy (Simva-only: 40mg) in high-risk participants (registry name: ClinicalTrials.gov, registration number: NCT00202878, and the date of registration: September 13, 2005) ^28^. Details of the endpoint, genotyping, genotype QC and imputation for the GWAS analyses are introduced elsewhere. ^18^ We assume the underlying causal structure is approximated by the mediator structure defined in Figure 1A.

To illustrate numerically the regression relationship between baseline-adjusted and unadjusted estimates in clinical trial data, we examined the association between *APOE* rs7412 and LDL-C change from baseline in the Simva-only and Simva+EZ arms of the IMPROVE-IT GWAS data (Table 3). For more details of the IMPROVE-IT GWAS data and previous GWAS analyses, please refer to Zhang et al. ^18^. Briefly, the analysis set comprises the 5,661 participants of European ancestry that were randomized to two treatment arms. In each arm, stage 1 regressed the log-ratio CFB in LDL-C on age, sex, prior lipid-lowering therapy, early acute coronary syndrome (ACS) trial treatment, high-risk ACS diagnosis and the top five ancestry principal components (plus log baseline LDL-C for the adjusted model), and stage 2 regressed the residuals on rs7412 genotype dosage. 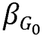 is from the regression of log baseline LDL-C on genotype and the same covariates, and 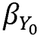 from the stage-1 adjusted model. We focused on the rs7412 SNP because it was the only variant reported with a directly comparable phenotype in both Zhang et al. ^18^ and Sadler et al. ^19^. Within-arm analyses were conducted to provide direct comparison with Sadler et al. ^19^ In both arms, the baseline-unadjusted estimates closely matched the baseline-adjusted estimate plus the product of the genetic effect on baseline LDL-C and the baseline effect on LDL-C change, which is consistent with the relationship in Equation 6. For example, in the Simva-only arm, the adjusted estimate 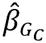 was 0.120, the baseline-mediated component 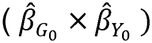 was −0.031, and their sum was 0.089, matching the observed unadjusted estimate of 0.089 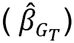. Similarly, in the Simva+EZ arm, the baseline-adjusted estimate of 0.203 plus the mediated component of −0.032 yielded 0.171, reproducing the observed unadjusted estimate of 0.172 to rounding precision. This additive decomposition is an algebraic property of linear regression: it holds exactly for the raw estimates and is likewise preserved under linear scaling (e.g., in the Simva-only arm, the estimated values after scaling phenotypes give 0.343 + (−0.088) = 0.255, equal to the observed scaled estimate of 0.255).

**Table 3.** Association effect size estimates for APOE rs7412 with LDL-C change from baseline, comparing Sadler et al. ^19^ (an observational study with EHR data) and IMPROVE-IT PGx GWAS (a randomized clinical trial) ^18,28^. Columns show the conditional genetic effect (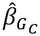, baseline-adjusted), the mediated component 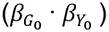, and the total genetic effect (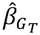, baseline-unadjusted). Association results are shown separately for the Simvastatin (Simva-only) arm and the Simvastatin + Ezetimibe (Simva+Ez) arm in the IMPROVE-IT PGx

| **rs7412 (*APOE*)** |  |  | ***β* and *p*-value from Statin-Free\* or Simva-only\*\* Arm** |  |  |  |  | ***β* and *p*-value from Statin Users\* or Simva+Ez\*\* Arm** |  |  |  |  |
| **Study** | **Ref.** | **Transformation** | $\hat{\beta}_{G_0}$<br>**(*p*-val)** | $\hat{\beta}_{Y_0}$<br>**(*p*-val)** | $\hat{\beta}_{G_0}\hat{\beta}_{Y_0}$ | $\hat{\beta}_{G_C}$<br>**(*p*-val)** | $\hat{\beta}_{G_T}$<br>**(*p*-val)** | $\hat{\beta}_{G_0}$<br>**(*p*-val)** | $\hat{\beta}_{Y_0}$<br>**(*p*-val)** | $\hat{\beta}_{G_0}\hat{\beta}_{Y_0}$ | $\hat{\beta}_{G_C}$<br>**(*p*-val)** | $\hat{\beta}_{G_T}$<br>**(*p*-val)** |
|---|---|---|---|---|---|---|---|---|---|---|---|---|
| UK Biobank | Sadler et al. (2025) | Scaled+INV | 0.63<br>(<e-300) | — | — | 0.26<br>(4.8e-102) | 0.01<br>(0.59) | 0.63<br>(<e-300) | — | — | 0.41<br>(1.1e-39) | 0.28<br>(3.5e-19) |
| IMPROVE-IT | Zhang et al. (2022) | Raw | 0.065<br>(1e-12) | −0.473<br>(1e-61) | -0.031 | 0.120<br>(2.6e-19) | 0.089<br>(2.3e-10) | 0.063<br>(2.2e-11) | −0.508<br>(6.6e-43) | -0.032 | 0.203<br>(8.7e-32) | 0.172<br>(1.9e-21) |
|  |  | Scaled | 0.286<br>(1e-12) | −0.309<br>(1e-61) | -0.088 | 0.343<br>(2.6e-19) | 0.255<br>(2.3e-10) | 0.278<br>(2.2e-11) | −0.284<br>(6.6e-43) | -0.079 | 0.498<br>(8.7e-32) | 0.420<br>(1.9e-21) |
|  |  | Scaled+INV | 0.286<br>(1e-12) | −0.309<br>(1e-61) | -0.088 | 0.412<br>(1e-20) | 0.300<br>(1e-10) | 0.278<br>(2.2e-11) | −0.284<br>(6.6e-43) | -0.079 | 0.569<br>(7.7e-32) | 0.474<br>(1.8e-22) |

GWAS.
**\*** The two arms are labelled *Statin-Free* and *Statin Users* in UK Biobank (from Sadler et al.<sup>19</sup>).
**\*\*** The two arms are labelled *Simva-only* (simvastatin) and *Simva+Ez* (simvastatin + ezetimibe) in IMPROVE-IT <sup>18,28</sup>.
— Values not reported/not able to be calculated based on results in Sadler et al. <sup>19</sup>
Raw: effect size estimates using untransformed phenotype values.
Scaled: estimates using standardized phenotype values (centered and scaled to unit variance).
Scaled+INV: estimates using standardized and rank-based inverse-normal transformed phenotype values. In the Sadler et al. <sup>19</sup> rows the transformation is instead applied to the phenotype before covariate adjustment. In Zhang et al. <sup>18</sup>, residuals from the covariate-adjusted stage-1 fits (on the scaled phenotype) were rank-based inverse-normal transformed before the stage-2 genotype test.

The decomposition holds only approximately after rank-based inverse-normal transformation (INV), which is a nonlinear, rank-preserving operation. This discrepancy arises because INV breaks the linear algebraic identity underlying Equation 6: after nonlinear transformation, the OLS coefficients from the baseline-adjusted model no longer combine additively to reproduce the unadjusted coefficient. Researchers applying INV to residuals between estimation stages should be aware that Equation 6 provides only an approximation in this setting and should interpret the decomposition cautiously.

After running the stage-2 genotype test on scaled, INV-transformed stage-1 residuals on IMPROVE-IT, the estimated conditional genetic effects 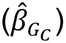 are of similar magnitude to those reported in Sadler et al., differing by 0.003 (Sadler et al.: 0.409; IMPROVE-IT Simva-only: 0.412), and the estimated total genetic effects 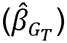 differ by 0.016 (Sadler et al.: 0.284; IMPROVE-IT: 0.300). These results suggest that the point estimate of genetic effects is of comparable magnitude and direction between the IMPROVE-IT and EHR observational data in Sadler et al., though we cannot formally compare them without standard errors from Sadler et al. Because the two studies also differ in transformation order, covariates, phenotype definition and population, this comparison is descriptive only and does not imply that these two studies estimate the same parameter. The discrepancy in estimates may reflect differences in population composition, sample size, phenotype definition (EHR-derived longitudinal change vs. trial-defined CFB), or residual confounding in the observational setting. Sadler et al. 19 interpreted the baseline-adjusted estimates as biased in the observational EHR setting. Our results do not contradict that interpretation; rather, they offer a complementary view under a baseline-as-mediator structure. In the IMPROVE-IT setting, both the conditional and total genetic effects are interpretable estimands under the assumptions of Section 3.1, consistent with the theoretical derivation in Section 3.1 and the simulations in Section 3.2. Under the collider or treatment-selection structures, which are more likely to apply in observational data, the same baseline-adjusted estimates do not represent the genotype-on-CFB effects.

## 4. Discussion

This study reframes baseline adjustment in PGx analyses of CFB outcomes as a problem of causal structure and estimand choice rather than modelling convention. In this paper, we use two distinct but complementary components to elaborate on this. First, we review the literature on PGx baseline adjustment and covariate adjustment and develop a causal framework that distinguishes three roles of baseline in PGx change-from-baseline analyses: mediator, collider and treatment-selection variable under RCT and observational EHR study designs. Second, we further provide an empirical demonstration in the mediator setting using simulations and RCT data. These two components serve different purposes: the literature review establishes the conceptual framework, whereas the empirical analyses demonstrate how baseline adjustment behaves in the mediator setting, specifically highlighting its impact on targeting different estimands when baseline is plausibly part of the causal pathway.

Our previous work ^18^ examines baseline adjustment in an RCT context using simulations and IMPROVE-IT data and showed that baseline adjustment controls the type I error for the conditional genetic effect when baseline lies on the causal pathway from genotype to response. The paper extends these findings by situating baseline adjustment within a broader causal framework and by demonstrating that baseline-adjusted and unadjusted analyses target fundamentally different estimands, rather than serving as interchangeable approaches. This unified perspective explains the variability in conclusions across studies of baseline adjustment and underscores the importance of considering the estimand implied by baseline’s causal role. In this sense, the paper generalizes its mediator-setting results to a broader estimand-based interpretation of baseline adjustment in PGx CFB analyses.

### 4.1 Reconciling the PGx literature through the causal framework

Our findings help explain why the recent PGx literature appears inconsistent: the disagreement reflects differences in causal structure and estimand, not a contradiction in statistical principles. In other words, the literature is consistent once study design and causal structure are taken into account. Previous studies have examined baseline adjustment extensively in observational EHR settings, where treatment initiation, cohort entry, follow-up, and unmeasured severity are often influenced by baseline values and where conditioning on baseline can induce collider or selection bias ^10,11,17,20,29^. The present work focuses instead on the mediator structure, which is especially relevant to randomized trials, to clarify the estimands targeted by baseline-adjusted and baseline-unadjusted analyses under that setting. Under the mediator structure in Figure 1A, the baseline-unadjusted model estimates the total genetic effect on CFB, whereas the baseline-adjusted model estimates the conditional genetic effect given baseline. Equation 6 formalizes this relationship by decomposing the total effect into the conditional effect and the component mediated through baseline. The two models therefore target different estimands.

Our simulations were consistent with this framework. When data were generated under the mediator structure, the baseline-adjusted model controlled type I error across the parameter settings examined and recovered the conditional genetic effect with little bias. By contrast, the baseline-unadjusted model combined the conditional effect with the component mediated through baseline. When genotypes affected baseline and baseline affected CFB, this led to excess rejections (inflated type I errors) when the unadjusted model was used to test the null hypothesis of no conditional genetic effect. The apparent power advantage of the unadjusted model in some settings was therefore largely attributable to the baseline-mediated component of the total effect rather than improved detection. Together, the statistical derivation and the simulation results support the baseline-adjusted model as the appropriate estimator when the target is the conditional genetic effect under the mediator structure.

The IMPROVE-IT analysis provided an empirical example of the same decomposition in an RCT. The study is compatible with the mediator structure considered in theoretical and simulation analyses, provided the assumptions hold in Section 3.1. For *APOE* rs7412, the adjusted and unadjusted estimates followed the relationship predicted by Equation 6, with their difference corresponding to the baseline-mediated component. This does not imply that one model is universally preferable; rather, it shows that in randomized trials the two models answer different but interpretable questions. The IMPROVE-IT example also highlights a practical limitation: the additive decomposition holds exactly for raw and linearly scaled phenotypes, but only approximately after rank-based inverse-normal transformation, which disrupts the linear identity underlying Equation 6.

The interpretation changes in observational PGx studies. In EHR and biobank settings, treatment initiation often depends on baseline values, follow-up measurements reflect patterns of clinical care, and unmeasured determinants of disease severity may affect both baseline and follow-up. Under these conditions, baseline may lie on a collider or treatment-selection path rather than acting solely as a mediator. Conditioning on baseline can then induce a non-causal association. This likely explains why Oni-Orisan et al. (2020) ^17^, Sadler et al. ^19^, and Atapattu Mudiyanselage ^20^ reached conclusions that differ from those obtained in RCT settings. These results are not contradictory; they arise from different causal structures.

More broadly, this problem is a PGx instance of Lord’s paradox ^30-32^: baseline-adjusted and -unadjusted analyses of the same outcome can yield different answers because they target different causal questions ^31^. In this setting, the central issue is not whether ANCOVA or change-score analysis is preferable in general, but which estimand is identified under the assumed role of baseline. Regression coefficients are not intrinsically self-interpreting; their meaning depends on the causal structure under which they are estimated.

### 4.2 Practical guidelines

Based on the literature review, statistical derivation, simulations and IMPROVE-IT data analysis, we recommend that the decision to adjust for baseline values in PGx analyses of CFB outcomes should be justified by the underlying causal structure of the data-generating process rather than by default conventions. In practice, this means building an analysis from a DAG that reflects how the study was designed and how the data were generated.

Four design features largely determine the role of baseline in that DAG. The first is whether treatment assignment or initiation depends on baseline, as in randomization versus initiation at a clinical threshold or baseline-based eligibility. The second is whether cohort inclusion or the availability of follow-up depends on baseline. The third is whether unmeasured factors such as diet or adherence are likely to affect both baseline and follow-up. The fourth is whether baseline is measured with substantial error. Taken together, these features indicate whether baseline is better viewed as a mediator, a collider, a treatment-selection variable (Figure 1; Table 2) or part of a more complex structure. These features do not map directly onto study type. For example, an RCT with threshold-based enrichment can inherit the treatment-selection structure, whereas an observational study without these features can support the same analysis as that in an RCT.

Once the DAG is specified, the causal assumptions it implies and the estimand of interest should be stated explicitly. Taking the mediator structure as an example, the assumptions are those of Section 3.1: linear relationships among genotype, baseline and CFB; no unmeasured confounding of genotype, baseline and CFB conditional on the observed covariates X; and no interaction between genotype and baseline. Under these assumptions, two estimands are defined. The conditional genetic effect is the association between genotype and CFB among individuals with the same baseline value, and the total genetic effect also includes the component acting through baseline (Equation 6).

The statistical model then follows from the DAG, the assumptions and the estimand, and it determines whether baseline should be adjusted for. When the design supports the mediator structure, we recommend the baseline-adjusted model as the primary analysis. This model targets the conditional genetic effect. In our simulations, it can control type I error in all settings, and its power did not depend on the size or direction of the genotype effect on baseline (Figures 3 and 4). The baseline-unadjusted model gives a valid test of the total genetic effect, but its type I error is inflated when it is used to test the conditional effect (Figure 3). Its power was also lowest when the conditional and mediated components had opposite signs, because these two partly cancel out. Reporting the unadjusted estimate as a secondary analysis therefore shows how much of the genetic association acts through baseline.

The recommendation is different when treatment initiation, cohort inclusion or follow-up depends on baseline, or when unmeasured common causes of baseline and follow-up are plausible. In those settings, baseline adjustment should not be the default. The adjusted model can induce collider bias and produce false-positive associations (Section 2.2). Stratifying by treatment status can also introduce selection bias even without adjusting for baseline. Analyzing untreated alongside treated individuals may help to detect this bias but does not remove it (Section 2.2.3), so results from these designs should be interpreted with caution. In all settings, the data transformation for analysis should be appropriately chosen with both the distribution of CFB outcome and the target estimand in mind. A transformation such as inverse-normal transformation may be needed for skewed CFB outcomes, but the decomposition in Equation 6 holds exactly only for raw or linearly scaled phenotypes and only approximately after the transformation.

We therefore suggest minimum reporting elements for PGx studies of quantitative CFB outcomes: the DAG of the assumed model structure, the corresponding causal role of baseline and the design features that support it, the target estimand, and the reason the chosen model identifies that estimand under the assumed structure. When both baseline-adjusted and unadjusted analyses are presented, they should be described as estimates of different quantities under different assumptions.

### 4.3 Limitations

This study has several limitations. First, the three example causal roles of baseline are not exhaustive. Real PGx studies may combine mediation, treatment selection, heterogeneous follow-up, measurement error, and residual confounding in ways not fully captured by a single diagram.

Second, statistical derivation, simulations, and empirical illustration focus on the mediator structure. That choice was deliberate because it allowed us to clarify the distinction between total and conditional genetic effects. We did not provide parallel derivations or bias quantification for the collider and treatment-selection structures introduced in Section 2 although we provided substantial evidence from the literature review in observational study settings. Those settings are likely to be especially important in observational PGx studies, and further methodological work is warranted.

Third, the empirical example is restricted to a single randomized trial and one highlighted variant, *APOE* rs7412. This example is useful for illustrating the decomposition predicted by Equation 6, but it does not cover the full range of phenotype definitions and analysis pipelines used in PGx studies. Replication in additional trial datasets and in observational cohorts with well-characterized treatment-selection mechanisms would help define the scope of the framework more clearly.

Fourth, common preprocessing choices can complicate interpretation. In the IMPROVE-IT PGx example, the decomposition between total and conditional effects held exactly under raw and linearly scaled phenotypes but only approximately after inverse-normal transformation. Because nonlinear transformations are widely used in large-scale genetic association studies, further work is needed to determine how they affect the causal interpretation of adjusted and unadjusted effect estimates.

Taken together, these limitations point to a broader agenda. Future work should extend the present framework beyond the mediator setting, quantify the bias induced by baseline adjustment under collider and treatment-selection structures, and evaluate when correction methods are needed in observational PGx analyses.

## 5. Conclusions

Baseline adjustment in PGx analyses of CFB outcomes is a context-dependent causal decision, not a universal statistical rule. The literature indicates that baseline may function as a mediator, a collider or a treatment-selection variable, and these roles imply different analytic consequences. Its validity depends on the causal role of baseline and the estimand of interest. Under a mediator structure, baseline-adjusted and unadjusted models estimate different but interpretable quantities: the conditional and total genetic effects, respectively. When treatment initiation, cohort inclusion or follow-up depends on baseline, or unmeasured factors link baseline and follow-up, baseline may instead act as a collider or selection variable, and conditioning on baseline can induce bias and generate misleading associations. Overall, baseline adjustment should be guided by the study-specific role of baseline, an explicit causal model, a clearly defined estimand and a design-specific interpretation of the analysis results. This framework helps explain apparently conflicting findings in the literature and provides a principled basis for model choice in PGx studies of drug response.

## Declarations

## DATA AVAILABILITY

MSD’s data sharing policy, including restrictions, is available at http://engagezone.msd.com/ds_documentation.php. Requests for access to the GWAS summary statistics results from this IMPROVE-IT clinical study data can be submitted through the EngageZone site or via email to.

## CODE AVAILABILITY

No new algorithms or methods were developed for this analysis. All analyses conducted used standard statistical methods as outlined in the Methods section and key tables and figures. R codes for the simulation and real data analyses are available at https://github.com/JustinaXie/Baseline-Adjustment-in-PGx.

## ACKNOWLEDGEMENTS

The authors would like to thank the study participants in the IMPROVE-IT trials. The authors received no financial support for the research, authorship, and/or publication of this article.

## References

1 Oni-Orisan, A. et al. Characterization of Statin Low-Density Lipoprotein Cholesterol Dose-Response Using Electronic Health Records in a Large Population-Based Cohort. Circ. Genom. Precis. Med. 11, e002043 (2018). 10.1161/CIRCGEN.117.002043

2 Postmus, I. et al. Pharmacogenetic meta-analysis of genome-wide association studies of LDL cholesterol response to statins. Nat. Commun. 5, 5068 (2014). 10.1038/ncomms6068

3 Zhou, K. et al. Variation in the glucose transporter gene SLC2A2 is associated with glycemic response to metformin. Nat. Genet. 48, 1055–1059 (2016). 10.1038/ng.3632

4 Guideline on adjustment for baseline covariates in clinical trials. Report No. EMA/CHMP/295050/2013, (European Medicines Agency, London, UK, 2015).

5 Adjusting for Covariates in Randomized Clinical Trials for Drugs and Biological Products: Guidance for Industry. Report No. FDA-2019-D-0934, (U.S. Department of Health and Human Services, Food and Drug Administration, Silver Spring, MD, USA, 2023).

6 Van Breukelen, G. J. ANCOVA versus change from baseline: more power in randomized studies, more bias in nonrandomized studies [corrected]. J. Clin. Epidemiol. 59, 920–925 (2006). 10.1016/j.jclinepi.2006.02.007

7 Yu, X. et al. Misstatements, misperceptions, and mistakes in controlling for covariates in observational research. elife 13, e82268 (2024). 10.7554/eLife.82268

8 Kahan, B. C., Jairath, V., Dore, C. J. & Morris, T. P. The risks and rewards of covariate adjustment in randomized trials: an assessment of 12 outcomes from 8 studies. Trials 15, 139 (2014). 10.1186/1745-6215-15-139

9 Barnett, A. G., van der Pols, J. C. & Dobson, A. J. Regression to the mean: what it is and how to deal with it. Int. J. Epidemiol. 34, 215–220 (2005). 10.1093/ije/dyh299

10 McArdle, P. F. & Whitcomb, B. W. Improper adjustment for baseline in genetic association studies of change in phenotype. Hum. Hered. 67, 176–182 (2009). 10.1159/000181156

11 Sorjonen, K., Ingre, M., Nilsonne, G. & Melin, B. Dangers of including outcome at baseline as a covariate in latent change score models: Results from simulations and empirical re-analyses. Heliyon 9, e15746 (2023). 10.1016/j.heliyon.2023.e15746

12 Gustavson, K. & Borren, I. Bias in the study of prediction of change: a Monte Carlo simulation study of the effects of selective attrition and inappropriate modeling of regression toward the mean. BMC Med. Res. Methodol. 14, 133 (2014). 10.1186/1471-2288-14-133

13 Glymour, M. M., Weuve, J., Berkman, L. F., Kawachi, I. & Robins, J. M. When is baseline adjustment useful in analyses of change? An example with education and cognitive change. Am. J. Epidemiol. 162, 267–278 (2005). 10.1093/aje/kwi187

14 Aschard, H., Vilhjalmsson, B. J., Joshi, A. D., Price, A. L. & Kraft, P. Adjusting for heritable covariates can bias effect estimates in genome-wide association studies. Am. J. Hum. Genet. 96, 329–339 (2015). 10.1016/j.ajhg.2014.12.021

15 Day, F. R., Loh, P. R., Scott, R. A., Ong, K. K. & Perry, J. R. B. A Robust Example of Collider Bias in a Genetic Association Study. Am. J. Hum. Genet. 98, 392–393 (2016). 10.1016/j.ajhg.2015.12.019

16 Tennant, P. W. G., Arnold, K. F., Ellison, G. T. H. & Gilthorpe, M. S. Analyses of ‘change scores’ do not estimate causal effects in observational data. Int. J. Epidemiol. 51, 1604–1615 (2022). 10.1093/ije/dyab050

17 Oni-Orisan, A. et al. The impact of adjusting for baseline in pharmacogenomic genome-wide association studies of quantitative change. npj Genom. Med. 5, 1 (2020). 10.1038/s41525-019-0109-4

18 Zhang, H., Chhibber, A., Shaw, P. M., Mehrotra, D. V. & Shen, J. A statistical perspective on baseline adjustment in pharmacogenomic genome-wide association studies of quantitative change. npj Genom. Med. 7, 33 (2022). 10.1038/s41525-022-00303-2

19 Sadler, M. C. et al. Leveraging large-scale biobank EHRs to enhance pharmacogenetics of cardiometabolic disease medications. Nat. Commun. 16, 2913 (2025). 10.1038/s41467-025-58152-3

20 Atapattu Mudiyanselage, K. Addressing Statistical Complexities in Modeling Treatment Effects from Repeated Measurements: A Simulation Study in Pharmacogenomics Master’s Programme in Mathematics and Statistics thesis, University of Helsinki, (2026).

21 Dudbridge, F. et al. Adjustment for index event bias in genome-wide association studies of subsequent events. Nat. Commun. 10, 1561 (2019). 10.1038/s41467-019-09381-w

22 Mahmoud, O., Dudbridge, F., Davey Smith, G., Munafo, M. & Tilling, K. A robust method for collider bias correction in conditional genome-wide association studies. Nat. Commun. 13, 619 (2022). 10.1038/s41467-022-28119-9

23 Tennant, P. W. G. et al. Use of directed acyclic graphs (DAGs) to identify confounders in applied health research: review and recommendations. Int. J. Epidemiol. 50, 620–632 (2021). 10.1093/ije/dyaa213

24 Etminan, M., Brophy, J. M., Collins, G., Nazemipour, M. & Mansournia, M. A. To Adjust or Not to Adjust: The Role of Different Covariates in Cardiovascular Observational Studies. Am. Heart. J. 237, 62–67 (2021). 10.1016/j.ahj.2021.03.008

25 Baron, R. M. & Kenny, D. A. The moderator-mediator variable distinction in social psychological research: conceptual, strategic, and statistical considerations. J Pers Soc Psychol 51, 1173–1182 (1986). 10.1037//0022-3514.51.6.1173

26 MacKinnon, D. P., Fairchild, A. J. & Fritz, M. S. Mediation analysis. Annu Rev Psychol 58, 593–614 (2007). 10.1146/annurev.psych.58.110405.085542

27 VanderWeele, T. J. Mediation Analysis: A Practitioner’s Guide. Annu Rev Public Health 37, 17–32 (2016). 10.1146/annurev-publhealth-032315-021402

28 Cannon, C. P. et al. Ezetimibe Added to Statin Therapy after Acute Coronary Syndromes. N. Engl. J. Med. 372, 2387–2397 (2015). 10.1056/NEJMoa1410489

29 Hernan, M. A., Hernandez-Diaz, S. & Robins, J. M. A structural approach to selection bias. Epidemiology 15, 615–625 (2004). 10.1097/01.ede.0000135174.63482.43

30 Lord, F. M. A paradox in the interpretation of group comparisons. Psychol. Bull. 68, 304–305 (1967). 10.1037/h0025105

31 Pearl, J. Lord’s Paradox Revisited – (Oh Lord! Kumbaya!). J. Causal Inference 4, 20160021 (2016). 10.1515/jci-2016-0021

32 Tennant, P. W. G. et al. Lord’s ‘paradox’ explained: the 50-year warning on the use of ‘change scores’ in observational data. (2023). <https://arxiv.org/abs/2302.01822>.

