## Supplementary Information for "Baseline Adjustment in Pharmacogenomic Change-from-Baseline Analyses: A Literature Review, Causal Framework, and Estimand-Based Perspective"

* **Correspondence:** Judong Shen [judong.shen@merck.com](mailto:judong.shen@merck.com)

**This file includes:**

Supplementary Figures 1 – 5

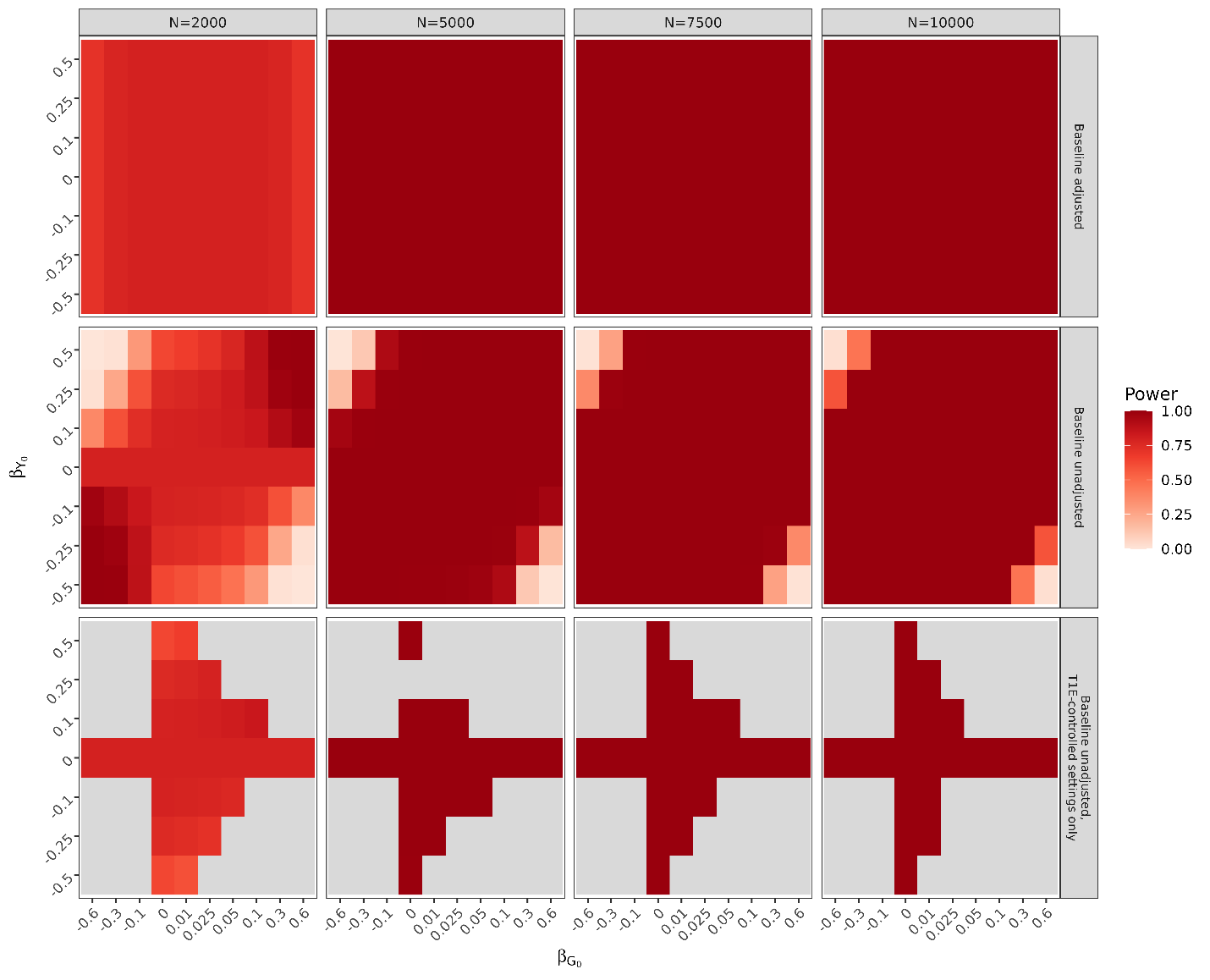

**Supplementary Figure 1. Power heatmap for the baseline-adjusted model (top row), baseline-unadjusted model (middle row), and baseline-unadjusted model restricted to settings with controlled type I error (bottom row) under a conditional genetic effect** $\boldsymbol{\beta}_{\boldsymbol{G}_{\boldsymbol{C}}}$**= 0.25.** The panel from left to right shows the power under different sample sizes. Color intensity represents statistical power (0 to 1). When $N=2000$, model exhibits irregular power patterns that depend strongly on the direction and magnitude of $\beta_{G_{0}}$ and$\beta_{Y_{0}}$. the baseline-adjusted model shows uniformly distributed power across all settings with varied $\beta_{G_{0}}$ and $\beta_{Y_{0}}$, whereas the Baseline-unadjusted When $N$ becomes larger, the power of Baseline-unadjusted and adjusted model almost becomes 1, and the power of unadjusted model in the top left corner and bottom right bottom corner are low. After excluding settings with type I error > 10% (shown in gray), the power pattern of the baseline-adjusted model remains unchanged (the same as top row), whereas the baseline-unadjusted model contains a large gray region.

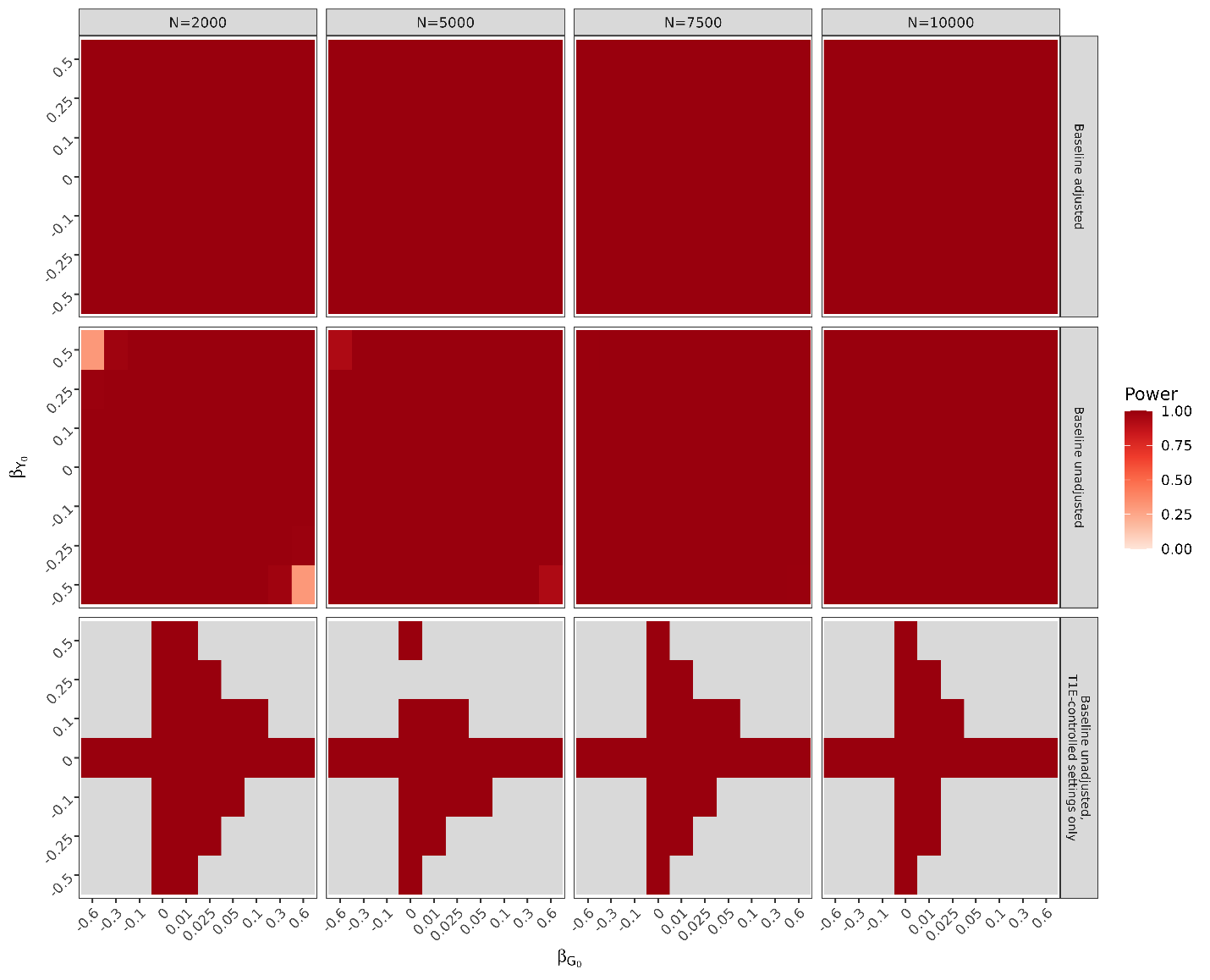

**Supplementary Figure 2. Power heatmap for the baseline-adjusted model (top row), baseline-unadjusted model (middle row), and baseline-unadjusted model restricted to settings with controlled type I error (bottom row) under a conditional genetic effect** $\boldsymbol{\beta}_{\boldsymbol{G}_{\boldsymbol{C}}}$**= 0.5.** The panel from left to right shows the power under different sample sizes. Color intensity represents statistical power (0 to 1). The power of Baseline-unadjusted and adjusted model almost becomes 1. When $N=2000$, the power of unadjusted model in the top left corner and bottom right bottom corner are low. After excluding settings with type I error > 10% (shown in gray), the power pattern of the baseline-adjusted model remains unchanged (the same as top row), whereas the baseline-unadjusted model contains a large gray region.

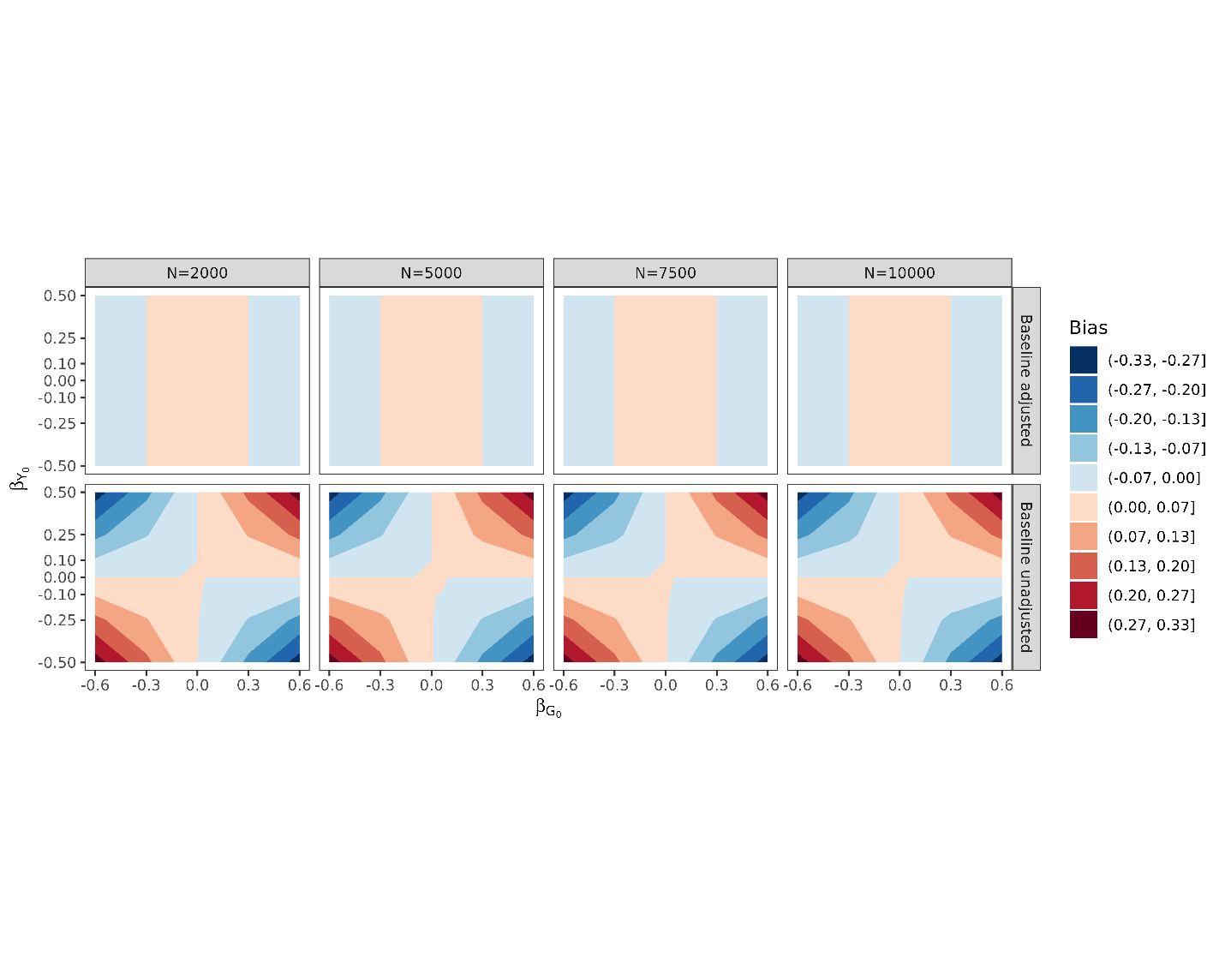

**Supplementary Figure 3. Heatmap of the deviation from the conditional effect** $\boldsymbol{(}\boldsymbol{\beta}_{\boldsymbol{G}_{\boldsymbol{C}}}\boldsymbol{=0.1)}$ **for the baseline-adjusted model (top row) and baseline-unadjusted model (bottom row) across sample sizes** $\boldsymbol{N=2000, 5000, 7}\boldsymbol{500,}\boldsymbol{10000}$**.** Color encodes the magnitude and direction of bias, with blue indicating negative bias and red indicating positive bias. The baseline-adjusted model shows negligible bias across all parameter settings, while the Baseline-unadjusted model exhibits bias that depends on $\beta_{G_{0}}$and $\beta_{Y_{0}}$, consistent with the theoretical relationship in Equation 6.

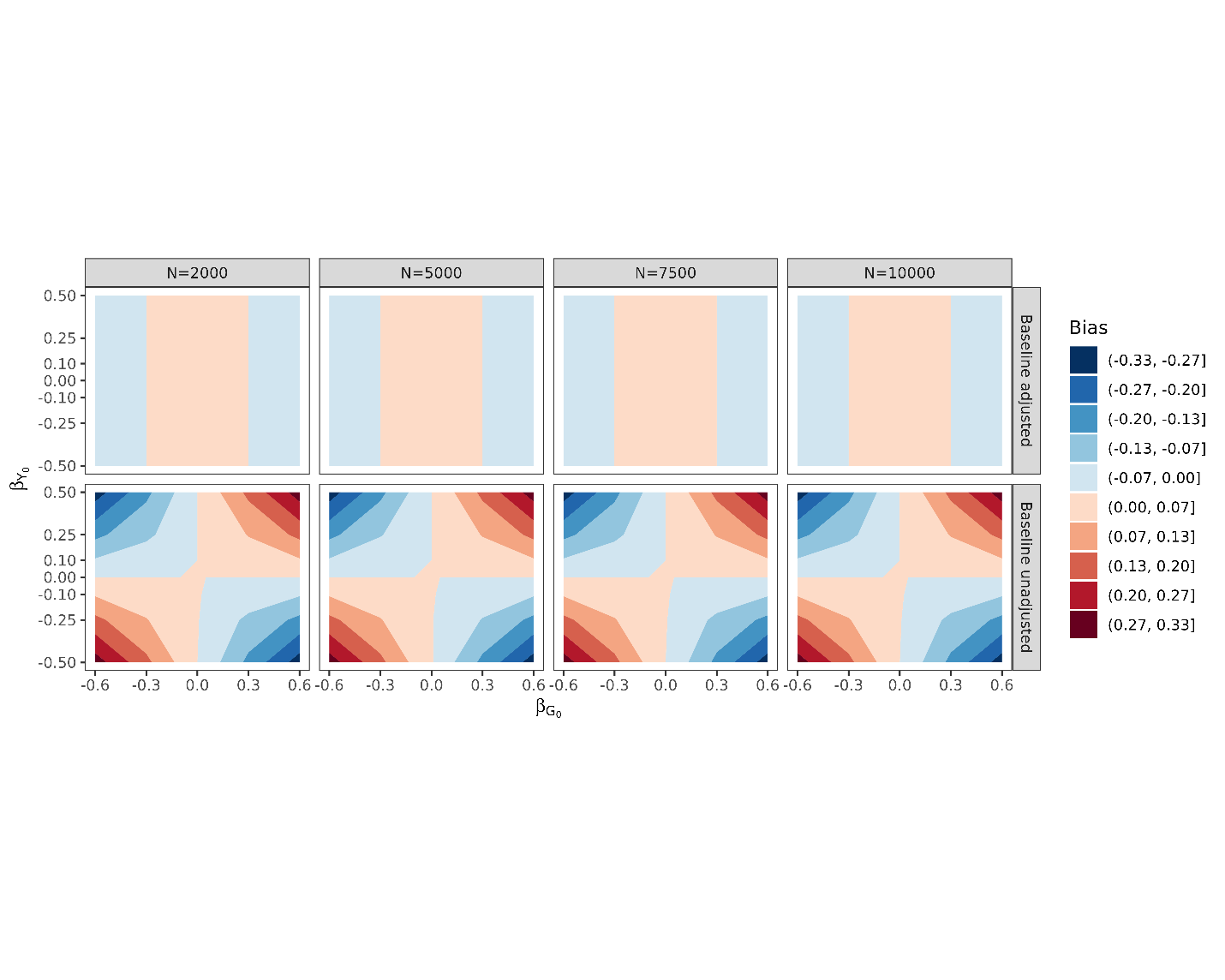

**Supplementary Figure 4. Heatmap of the deviation from the conditional effect** $\boldsymbol{(}\boldsymbol{\beta}_{\boldsymbol{G}_{\boldsymbol{C}}}\boldsymbol{=0.25)}$ **for the baseline-adjusted model (top row) and baseline-unadjusted model (bottom row) across sample sizes** $\boldsymbol{N=2000, 5000, 7}\boldsymbol{500,}\boldsymbol{10000}$**.** Color encodes the magnitude and direction of bias, with blue indicating negative bias and red indicating positive bias. The baseline-adjusted model shows negligible bias across all parameter settings, while the Baseline-unadjusted model exhibits bias that depends on $\beta_{G_{0}}$and $\beta_{Y_{0}}$, consistent with the theoretical relationship in Equation 6.

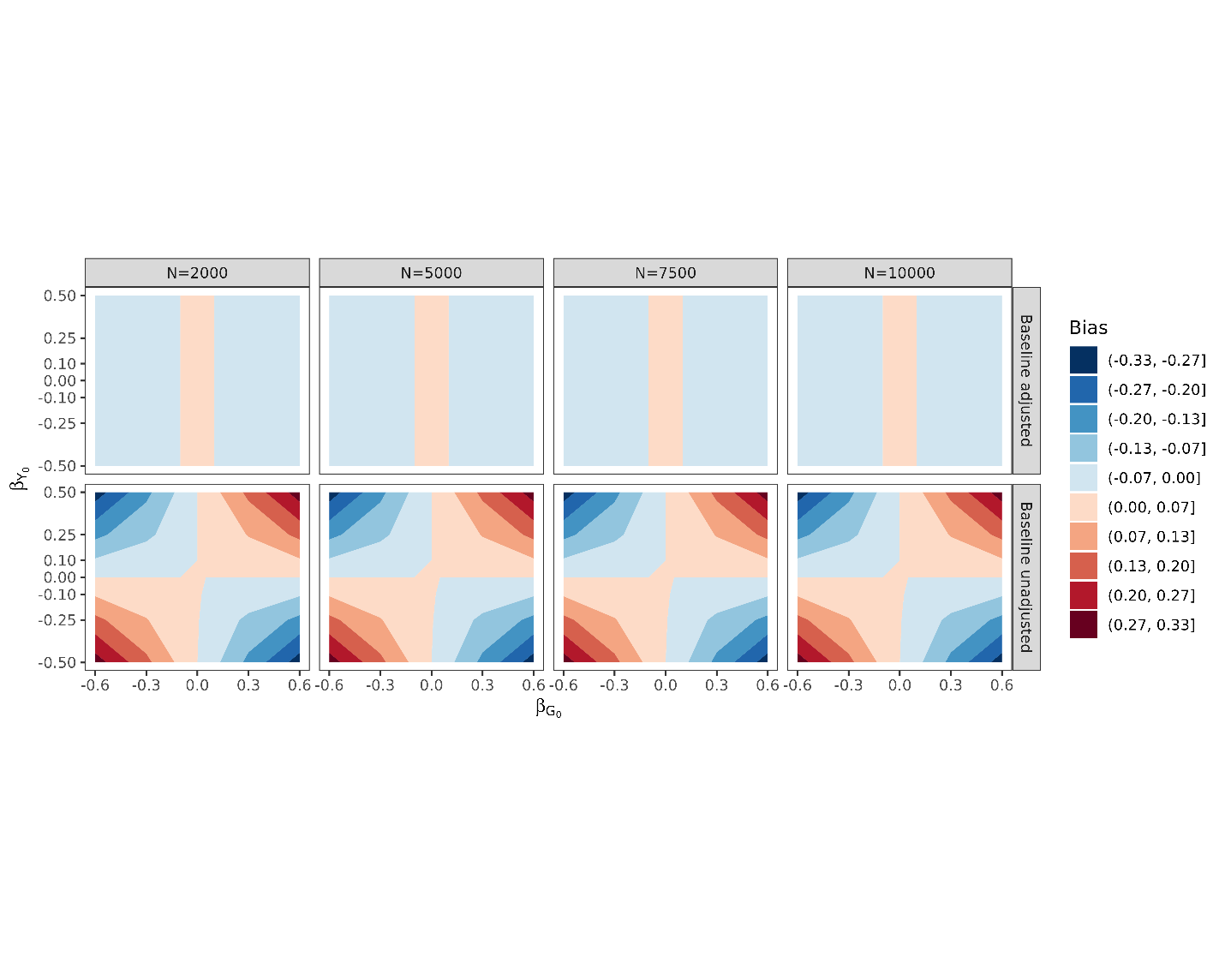

**Supplementary Figure 5. Heatmap of the deviation from the conditional effect** $\boldsymbol{(}\boldsymbol{\beta}_{\boldsymbol{G}_{\boldsymbol{C}}}\boldsymbol{=0.25)}$ **for the baseline-adjusted model (top row) and baseline-unadjusted model (bottom row) across sample sizes** $\boldsymbol{N=2000, 5000, 7}\boldsymbol{500,}\boldsymbol{10000}$**.** Color encodes the magnitude and direction of bias, with blue indicating negative bias and red indicating positive bias. The baseline-adjusted model shows negligible bias across all parameter settings, while the Baseline-unadjusted model exhibits bias that depends on $\beta_{G_{0}}$and $\beta_{Y_{0}}$, consistent with the theoretical relationship in Equation 6.
